# Amyloid PET Status Defined by Clinical Read versus Centiloid Quantitation: Discordance as an Indicator of Emergent Pathology

**DOI:** 10.64898/2026.12.03.26369594

**Authors:** Margo B. Heston, Ganna Blazhenets, Piyush Maiti, David N. Soleimani-Meigooni, Zoe Lin, Aidyn Rose Hills, Charles C. Windon, Gautam Tammewar, Jeffrey L. Dage, Ani Eloyan, Paul S. Aisen, Laurel A. Beckett, Dustin B. Hammers, Walter A. Kukull, William J. Jagust, Susan M. Landau, Robert A. Koeppe, Bernardino Ghetti, Lea T. Grinberg, Melissa E. Murray, Maria C. Carrillo, Bradford C. Dickerson, Liana G. Apostolova, Gil D. Rabinovici, Renaud La Joie, the LEADS Consortium, the Alzheimer’s Disease Neuroimaging Initiative

## Abstract

**Objective:** Evaluating amyloid positron emission tomography (PET) positivity has revealed some images show visual read and quantitation discordance. We aimed to evaluate whether discordance reflects visual reader/quantitation error or amyloid PET signal approaching positivity, where adjudication is most challenging.

**Methods:** Amyloid PET from the Longitudinal Early-onset Alzheimer’s Disease Study and Alzheimer’s Disease Neuroimaging Initiative (N=1852) underwent dichotomous interpretations by experienced readers (clinical read positive, C+) and quantitation (≥18 centiloids, Q+). We compared demographics, *APOE* genotype, neuroimaging, and fluid biomarkers between C+Q-, C-Q+, and C-Q-.

**Results:** One hundred eighteen scans (6%) were discordant (65 C-Q+, 53 C+Q-). C-Q+ were twice as likely as C+Q- to be female or *APOE*-ε4 carriers. C+Q- had higher centiloid values than C-Q- (mean=4 vs. 0 centiloids, *p*=.007), while C-Q+ showed only mild-to-moderate PET signal (mean=27 centiloids, range=18-56). C-Q+ had higher white matter binding than C+Q-. Amyloid PET accumulation rate was higher in discordant groups than in C-Q- (mean=1.7-1.9 vs. 0.25 CL/year, both *p*<.001). Of three discordant cases with autopsy (mean=1.1 years PET-to-autopsy), two showed high AD neuropathologic changes (one C+Q-, one C-Q+; both A3, B3, C3).

**Interpretation:** C/Q discordance likely indicates emergent amyloid pathology. High white matter binding may yield false positive quantitation due to signal bleed-in into the cortex. Women and *APOE*-ε4 carriers largely comprise the C-Q+ group whose clinical diagnosis may be affected in absence of quantitation. This underscores the complementary role of the two methods in clinical contexts.

## Introduction

With the regulatory approval of amyloid-targeting therapies, amyloid PET is increasingly used in clinical settings to measure amyloid-beta pathology *in vivo* and monitor treatment-related amyloid clearance^1–5^. Clinical interpretation of amyloid PET typically involves a visual read to determine whether the scan shows evidence for cortical tracer retention (i.e., “positive scan”). However, prescribing information for all FDA-approved amyloid tracers now indicates the complementary use of quantitation to aid PET interpretation^6–8^. Although these methods usually result in concordant visual and quantitative amyloid status, previous studies have shown that 8-15% of scans receive discordant statuses (i.e., visually positive and quantitatively negative, or vice versa)^9–11^. The reasons underlying visual-quantitative discordance remain unclear. Clarification is needed to determine whether imaging features may increase a scan’s likelihood of being discordant, and whether some demographic or clinical groups receive discordant classifications more often than others.

Discordance between visual and quantitative interpretation may occur because these methods use different target and reference regions to index amyloid PET signal. Visual interpretation involves comparing tracer uptake in the gray matter against the white matter which has high nonspecific binding in both negative and positive scans; amyloid positivity is then defined by a loss of contrast between the two tissue types^12^. By comparison, most amyloid PET quantitation approaches calculate the average signal intensity within a large, bilateral neocortical mask and divide it by the intensity within a reference region, typically the cerebellum where amyloid deposition occurs latest in the brain^13–15^. Heterogeneity in tracer uptake or volume among these tissue types and regions could influence visual or quantitative PET interpretation^16^. For instance, focal tracer binding (e.g. loss of gray/white contrast in a relatively small brain area) may be visually apparent but contribute little to the quantitative average across the large neocortical mask, resulting in a visually positive/quantitatively negative status. Alternatively, high signal in white matter bordering the cortex could bleed into the neocortical signal, artificially producing quantitative positivity for a visually negative scan. Atrophy could also impede visual interpretation by obscuring patterns of tracer uptake^17^, and can affect quantitation through partial volume effects, either reducing quantitation due to signal loss in the neocortical average or increasing quantitation due to signal loss in the reference region. These sources of error are likely compounded for people with early amyloid pathology, whose scans may be near the positivity threshold^10^ and are most susceptible to artifacts or confounds^16^.

In this study we combined data from the Longitudinal Early-Onset Alzheimer’s Disease Study (LEADS) and Alzheimer’s Disease Neuroimaging Initiative (ADNI) to characterize imaging and clinical correlates of visual-quantitative discordance. We hypothesized that unusually high or low white matter binding unrelated to amyloid pathology and focal cortical binding may produce discordance in cases that display early-stage pathology, which is sometimes captured by visual read or quantitation but not both methods. The overarching goal of the study was to clarify whether discordant scans are indicative of reader error or misquantification, or alternately represent a true signal of emergent amyloid pathology.

## Methods

### Study design and participants

LEADS and ADNI are longitudinal studies evaluating the clinical, imaging, and fluid biomarker trajectories of early-onset and late-onset Alzheimer’s disease (EOAD and LOAD)^18–21^. Inclusion criteria are published^21,22^ and data collection protocols are harmonized between the studies. We included participants who had ≥1 amyloid PET scan collected by May 2026 with a dichotomous amyloid PET status (positive/negative) determined via clinical interpretation (visual read with adjunct PET-only quantitation, see below) and magnetic resonance imaging (MRI)-based centiloid (CL) quantitation. For individuals who received amyloid-targeted therapy, only their pre-treatment scans were included. We selected participants’ first available scans with both clinical interpretation and MRI-guided CLs, and obtained clinical data most proximal to the amyloid scan date. Clinical data included demographics, apolipoprotein E (*APOE*) genotype, diagnostic summary, Clinical Dementia Rating, Mini Mental State Examination, and medical history. Study participants or their authorized representatives provided written consent before enrollment in accordance with the Declaration of Helsinki standards. ADNI study protocols were maintained under institutional review board review at each study site, including the University of California, San Francisco (UCSF). LEADS protocols were maintained by a central institutional review board at Indiana University.

### T1-weighted MRI and volume quantitation

FreeSurfer 7 was used to calculate brain volume metrics using the T1-weighted MRI scan (3T, sagittal 3D accelerated MPRAGE/IRSPGR sequence) closest in time to each amyloid PET scan. Cortical regions were defined with the Desikan-Killiany atlas^23^ and subcortical regions were defined with the FreeSurfer probabilistic subcortical atlas^24,25^. For statistical analysis, we included total intracranial volume and calculated bilateral volumes for the global neocortex, corpus callosum, eroded subcortical white matter, and lateral occipital cortex. Exploratory analyses included bilateral volumes for each atlas-defined region.

### Amyloid and tau PET data acquisition, pre-processing, and quantitation

PET scans were collected using standardized protocols across ADNI and LEADS. ADNI amyloid scans used [^18^F]florbetaben (FBB), [^18^F]florbetapir (FBP), and [^18^F]flutafuranol (FFN), while all LEADS scans were collected with FBB. In both studies, [^18^F]flortaucipir (FTP) scans within one year of the amyloid scan were used to measure tau burden. [^18^F]MK6240 and [^18^F]PI2620 scans, which were acquired in some ADNI4 participants, were excluded from the dataset due to small sample size (N=9 and 3 discordant scans, respectively). Quality control of PET scans is centralized at the University of Michigan and includes image assessment to examine quality issues (attenuation correction, reconstruction, motion) and metadata verification (timing of injection and image acquisition, injected dose). All scans then undergo preprocessing, including frame realignment and averaging, spatial realignment and intensity scaling, and differential smoothing using scanner-specific Gaussian filters to harmonize effective resolution to an estimated 6 mm full width at half maximum.

MRI-guided processing was completed at University of California, Berkeley (ADNI) and UCSF (LEADS) following ADNI methods and a harmonized protocol (Fig S1) with FreeSurfer-based cortical and subcortical parcellations (see *T1-weighted MRI*). PET-only based quantitation was also used to support amyloid PET clinical reads (see *Amyloid PET positivity based on clinical read*); processing and quantitation methods were previously published^19^.

Cortical amyloid burden was quantified with FBB PET 90-110 minutes post-injection, and FBP and FFN PET 50-70 minutes post-injection, by calculating standardized uptake value ratios (SUVR) in a large neocortical target region (frontal, cingulate, parietal, and lateral temporal cortices) with a whole cerebellum reference region^13,19^. Global neocortical SUVRs were converted to CL using published translation equations^13^. Atypical patterns of cortical tracer uptake could prompt a positive visual read, and white matter binding can inflate CL values by spilling into cortical signal. To test these effects on discordant classification, we calculated bilateral volume-weighted average SUVRs for the corpus callosum, eroded white matter, and all cortical regions outside the global neocortex.

Tau PET signal was quantified with FTP PET 75-105 minutes post-injection. Bilateral average SUVRs were calculated in the entorhinal cortex and a temporal metaROI using an inferior cerebellar gray matter reference region^26^.

### Amyloid PET positivity based on clinical read (C)

Amyloid PET scans underwent clinical visual evaluation by an expert team of physicians at UCSF. We use the term “clinical read” rather than “visual read” to denote this because the clinical read process integrates visual reads and quantitation, consistent with new FDA radiotracer labels (Supplementary Methods)^19,27^. Briefly, readers first assign each scan a binary visual amyloid status while blinded to participants’ clinical characteristics, demographics, and quantitation. Readers then compare the visual amyloid status to the scan’s PET-only quantitative status based on tracer-specific thresholds. Scans undergo consensus review if 1) the visual read and PET-only quantitative amyloid statuses are discordant or 2) the reader deems the scan ambiguous or borderline even with visual/quantitation congruence. Consensus reads involve at least one additional reader blinded to the previous read and participant characteristics.

### Amyloid PET positivity from MRI-based quantitation (Q)

For this study we defined quantitative amyloid PET positivity with MRI-based centiloids (Supplementary Methods), using a threshold of CL≥18 that was identified in a meta-analysis of nearly 50,000 participants from 53 studies^28^. Centiloids were generated with a pipeline that is distinct from the PET-only quantitation used for clinical reads. Table S1 shows discordance rates across the C/Q classification procedure; initial visual reads blind to all quantitation produced 7% discordance with MRI-based quantitative amyloid status, and the clinical read process that integrated quantitation reduced discordance to 6%. We also determined whether discordance rates were dependent on the CL threshold by reclassifying the sample with a neuropathology-confirmed threshold of 24 CL^10,29^.

### Biofluid acquisition and biomarker analysis

Fluid biomarkers (Supplementary Methods) were assayed in plasma for both ADNI and LEADS, and in cerebrospinal fluid (CSF) for ADNI^30^. In ADNI, the Fujirebio Lumipulse G1200 platform measured Aβ42/40, ptau217/Aβ42, neurofilament light (NfL), and glial fibrillary acidic protein (GFAP) in plasma. Additionally, the C_2_N Precivity mass spectrometry platform measured plasma Aβ42/40, the ratio of phosphorylated tau-217 divided by non-phosphorylated tau-217 (ptau217/nptau217), and Amyloid Probability Score 2 (APS2)^31^. In CSF, Roche Elecsys assays measured ptau181/Aβ42 and tTau/Aβ42. In LEADS, the ALZpath assay measured plasma ptau217^32^. Plasma and CSF collected within 1.6 years of the C/Q-assessed scan were included in statistical analysis.

### Neuropathology

Autopsy data (Supplementary Methods) were obtained for ADNI and LEADS participants to compare amyloid PET data against ground truth neuropathology data. AD neuropathologic severity is reported following the 2012 NIA-AA guidelines^33^.

### Statistical analysis

Because we hypothesized that C/Q discordance indicates emergent amyloid pathology, all analyses tested three pairwise comparisons: C-Q+ vs. C-Q-, C+Q- vs. C-Q-, and C-Q+ vs. C+Q-. C+Q+ data are plotted to illustrate values of unambiguously positive amyloid PET scans, but are not included in statistical models. For all models, we applied the Benjamini-Hochberg procedure to control for inflated Type I error across the pairwise tests. Regressions did not include covariates because C/Q group sample sizes were imbalanced. Significance was determined with an FDR-corrected two-sided *α*<.05. Full statistical details are described in the Supplementary Methods.

Participant and scan characteristics were summarized per C/Q status, using mean and standard deviation (SD) values to describe continuous variables, and sample counts and percentages to describe categorical variables. We used linear regression to test whether C/Q groups differed by age at PET scan and MMSE. LEADS has a younger cohort than ADNI due to its specific inclusion of patients with early-onset Alzheimer’s disease (AD); to control for study-specific differences in age, we tested the age ∼ C/Q status models separately per cohort. We used logistic regression to test group differences in rates of cognitive impairment (MCI/dementia), CDR global score ≥1, *APOE*-ε4 carriership, female sex, history of cardiovascular disease or tobacco use/substance use disorder^34^ (Supplementary Methods), use of radiotracer (FBP or FBB), and visual read consensus required across C/Q groups. Models tested each clinical characteristic separately, specifying the clinical characteristic as the outcome and the C/Q group as the predictor.

Linear regression tested whether regional amyloid tracer uptake is associated with quantitative amyloid status. We first examined group differences in centiloid values using data from all three amyloid tracers, specifying centiloids as a continuous outcome and C/Q status as a categorical predictor. The same model was applied to FBB and FBP separately to test whether effects were consistent across radiotracers. FFN was not evaluated separately due to small cell sizes (0 C-Q+, 3 C+Q-). Signal from adjacent regions could spill into the global neocortical mask and artificially increase/decrease centiloids (i.e., produce partial volume effects). To test the potential role of partial volume effects, we applied the SUVR ∼ C/Q model using SUVRs in the corpus callosum, eroded white matter and cortical areas not included in the neocortical target region used for centiloid quantification. We confirmed eroded white matter partial volume effects by retesting the global neocortical SUVR model using a white matter reference region (SUVR_global neocort/subcort WM_) and comparing that with a neocortical SUVR model using a composite reference of the cerebellum, brainstem, and eroded white matter (SUVR_global neocort/composite_). Pre-specified exploratory analyses included each bilateral regional SUVR as a separate outcome, to identify individual brain regions that showed differences between C/Q groups.

We applied the same regression model to test C/Q group differences in other biomarkers of AD pathophysiology: tau PET and fluid biomarkers. Tau PET outcomes included entorhinal and temporal metaROI SUVR evaluated in separate models. Plasma biomarker models were tested separately to control for measurement differences across cohort and assay.

Lastly, we compared longitudinal amyloid trajectories across C/Q groups to determine whether discordant cases continued developing pathology. Linear mixed effects models with a random intercept effect per participant were applied to longitudinal amyloid data, specified as CL ∼ (time) + (time x C/Q status) + (participant ID random intercept). Due to study design, clinically interpreted scans were not always participants’ first scans. Thus, for some individuals quantitation was available for scans acquired before the C/Q scan; we centered time on the C/Q scan. Time and time-by-C/Q status effects were estimated with reference to C-Q- participants.

## Results

### Sample description

Of the 1852 participants in the full cohort (**Table 1**), 118 (6%) were C/Q discordant (**Fig 1A**), roughly evenly distributed between the C+Q- (n=53) and C-Q+ groups (n=65). When increasing the quantitative positivity threshold from 18 CL to 24 CL, 15 C+Q+ cases were reclassified as C+Q- and 30 C-Q+ cases became C-Q- (C+Q- n=68, C-Q+ n=35; Fig S2). Model outcomes from demographic/clinical comparisons are summarized in Tables S2-S4. C-Q+ were more likely than C+Q- to be female (60% vs. 32%, p=.004) and *APOE*-ε4 carriers (38% vs. 14%, p=.015). When stratifying the sample by cognitive status, discordance occurred in 8% (42/545) of cognitively unimpaired, 8% (59/696) of MCI, and 3% (16/543) of dementia participants (unimpaired vs. dementia *p*<.001, MCI vs. dementia *p<.*001).

**Figure 1.**
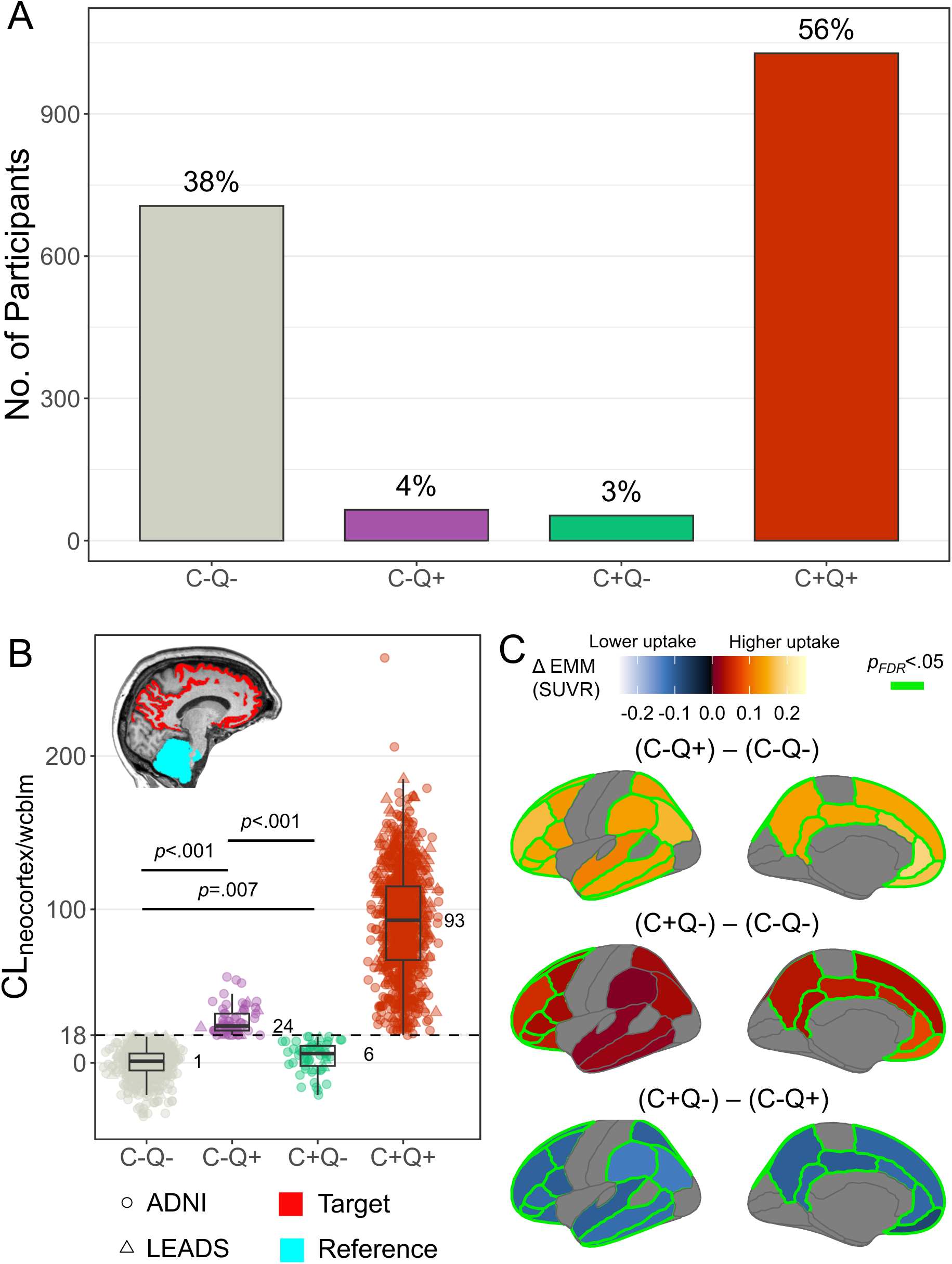
Clinical read/quantitation status distribution and neocortical amyloid burden by classification. C/Q status based on clinical reads conducted centrally at UCSF and a meta-analysis derived 18 CL threshold. Concordant negative (C-Q-) scans are shown in gray, and concordant positive (C+Q+) scans are in red. Discordant scans are in purple (C-Q+) and green (C+Q-). (**A**) Bar chart displays the proportions of the cohort by C/Q classification. (**B**) Scatter plots depict the distribution of centiloids across C/Q groups. ADNI and LEADS participants are depicted with circles and triangles, respectively. Median CL levels are displayed to the right of each group, and box-and-whisker plots indicate the interquartile range and extremes of the group-level distributions. Significance of CL ΔEMM across C-Q- and the discordant groups is denoted by *p*-values. (**C**) Regional CL ΔEMM shown between C-Q- and the discordant groups. ΔEMM are expressed as the difference between group 1 and 2 (i.e., 1 - 2). Warmer colors indicate that the regional SUVR is larger in group 1 than in group 2, and cooler colors indicate that the regional SUVR is smaller in group 1 than in group 2. Regions with significant group differences in tracer uptake (*p*<.05 Benjamini-Hochberg adjusted across 60 tests=20 regions x 3 pairwise tests per model) are outlined in green. Abbreviations: ADNI, Alzheimer’s Disease Neuroimaging Initiative; C, clinical read binary status (positive or negative); CL, centiloids; ΔEMM, estimated marginal mean difference; LEADS, Longitudinal Early-onset Alzheimer’s Disease Study; Q, quantitative binary status (positive or negative); SUVR, standardized uptake value ratio; wcblm; whole cerebellum.

**Table 1.** Demographic characteristics of the study sample.

| **Characteristic** | **C-Q-<br>N = 706** | **C-Q+<br>N = 65** | **C+Q-<br>N = 53** | **C+Q+<br>N = 1028** |
|---|---|---|---|---|
| Cohort, ADNI/LEADS (%ADNI) | 589/117 (83%) | 56/9 (86%) | 48/5 (91%) | 599/429 (58%) |
| Age at amyloid PET, mean (SD) |  |  |  |  |
| ADNI<sup>a</sup> | 72.4 (8.6) | 75.6 (6.8) | 74.0 (7.7) | 76.7 (6.8) |
| LEADS<sup>a</sup> | 57.5 (6.5) | 62.8 (2.1) | 60.4 (4.0) | 59.1 (4.1) |
| Sex, F/M (%F)<sup>b, c</sup> | 389/317 (55%) | 39/26 (60%) | 17/36 (32%) | 534/494 (52%) |
| N *APOE* ε4 alleles, 0/1/2 (%ε4 carriers)<sup>a, c</sup> | 504/140/5 (23%) | 37/18/5 (38%) | 43/7/1 (14%) | 350/455/167 (64%) |
| Unknown | 57 | 5 | 2 | 56 |
| Ethnoracial group, N (%) |  |  |  |  |
| Black | 140 (20%) | 10 (15%) | 2 (3.8%) | 98 (9.5%) |
| Latinx | 83 (12%) | 9 (14%) | 9 (17%) | 50 (4.9%) |
| White | 411 (58%) | 40 (62%) | 40 (75%) | 837 (81%) |
| All other ethnoracial groups | 72 (10%) | 6 (9.2%) | 2 (3.8%) | 43 (4.2%) |
| Cardiovascular disease history, N (%) | 543 (78%) | 55 (85%) | 44 (83%) | 694 (69%) |
| Unknown | 14 | 0 | 0 | 28 |
| Tobacco use/substance use disorder history, N (%) | 106 (15%) | 13 (25%) | 10 (19%) | 181 (18%) |
| Unknown | 14 | 0 | 0 | 28 |
| Cognitive status, CU/MCI/Dementia (%impaired)<sup>a</sup> | 365/262/62 (47%) | 22/32/10 (66%) | 20/27/6 (62%) | 138/375/465 (86%) |
| Unknown | 17 | 1 | 0 | 50 |
| CDR, 0/0.5/1 or higher (%1 or higher) | 362/296/32 (5%) | 23/36/5 (8%) | 20/27/6 (11%) | 144/577/256 (26%) |
| Unknown | 16 | 1 | 0 | 51 |
| MMSE score, mean (SD)<sup>a</sup> | 28.01 (2.30) | 27.14 (3.21) | 27.53 (2.59) | 24.21 (4.89) |
| Unknown | 2 | 0 | 0 | 7 |
| Consensus required, N (%)<sup>a, b, c</sup> | 91 (13%) | 32 (49%) | 48 (91%) | 86 (8.4%) |
| Amyloid PET signal, mean (SD) CL<sup>a, b, c</sup> | 0.15 (9.25) | 27.32 (9.08) | 3.72 (9.76) | 91.22 (34.19) |
| Amyloid tracer, FBB/FBP/FFN (%FBB) | 351/297/58 (50%) | 28/37/0 (43%) | 18/32/3 (34%) | 608/405/15 (59%) |
| Tau PET, N (%) | 492 (70%) | 49 (75%) | 38 (72%) | 743 (72%) |
| Fujirebio plasma in ADNI, N (%) | 511 (72%) | 45 (69%) | 37 (70%) | 394 (38%) |
| C2N plasma in ADNI, N (%) | 428 (61%) | 32 (49%) | 27 (51%) | 253 (25%) |
| Roche CSF in ADNI, N (%)<sup>a, b</sup> | 64 (9%) | 12 (18%) | 12 (23%) | 232 (23%) |
| ALZpath plasma in LEADS, N (%) | 99 (14%) | 9 (14%) | 5 (9%) | 367 (36%) |
| Neuropathology, N (%) | 3 (0.4%) | 1 (2%) | 2 (4%) | 61 (6%) |

<sup>a</sup>*p<sub>FDR</sub>*<.05, C-Q+ vs. C-Q-
<sup>b</sup>*p<sub>FDR</sub>*<.05, C+Q- vs. C-Q-
<sup>c</sup>*p<sub>FDR</sub>*<.05, C+Q- vs. C-Q+
Linear and logistic regression was used to test pairwise differences in continuous and categorical variables, respectively, across C/Q groups; C+Q+ was excluded from statistical analysis. Cognitive status was collapsed to cognitively unimpaired and impaired statuses before C/Q group comparison via logistic regression. Due to small cell sizes, ethnoracial composition of each C/Q group is presented descriptively. *P*-values were FDR adjusted across pairwise tests for each variable. Significant differences between groups are denoted with superscripts. Full model results are shown in Tables S3, S4 and S5. Abbreviations: ADNI, Alzheimer’s Disease Neuroimaging Initiative; *APOE*, apolipoprotein E; C, clinical read binary status (positive or negative); CDR, Clinical Dementia Rating global score; CL, Centiloids; CU, cognitively unimpaired; F/M, female/male sex; FBB, <sup>18</sup>F-Florbetaben; FBP, <sup>18</sup>F-Florbetapir; FFN, <sup>18</sup>F-Flutafuranol; HTN, hypertension; LEADS, Longitudinal Early-onset Alzheimer’s Disease Study; MCI, mild cognitive impairment; MMSE, Mini Mental State Examination; PET, positron emission tomography; Q, quantitative binary status (positive or negative).

### Amyloid PET signal and volume

By definition, C-Q+ had ≥18 CL and C+Q- had <18 CL (**Fig 1B**). However, nearly all C-Q+ participants had global neocortical signal <40 CL (n=4 with 45-56 CL). Furthermore, C+Q- showed higher centiloid values than C-Q- (mean 4 vs. 0 CL, *p*=.007) across both tracers (FBB mean 1.02 vs. 0.98 SUVR, *p*=.0022; FBP mean 1.02 vs. 0.99, *p*=.025; Fig S3A, Table S5).

Regional SUVR differences across C/Q groups were generally consistent across tracers, and exceptions are noted below. C-Q+ showed the highest binding in both cortical and subcortical regions across the three groups (all *p*<.05). C+Q- also had higher SUVRs than C-Q- in the posterior cingulate, precuneus and frontal regions of the centiloid mask (all *p*<.05; **Figs 1C**, S3B), and higher FBP SUVRs in the occipital cortex, corpus callosum, cuneus, and lingual gyrus (all FBP *p*<.05; Figs S4, S5, Table S6-S7).

In white matter, C-Q+ had more binding than C-Q-, while C+Q- had less white matter binding than C-Q- (both *p*<.01; **Figs 2A**, S6A, Table S7). SUVR_global neocort/subcort WM_ was elevated in both discordant groups compared to C-Q- (both *p*<.001) and did not significantly differ between the discordant groups (*p*>.1; **Figs 2B**, S6B, Table S8). In contrast, the SUVR_global neocort/composite_ maintained SUVR differences between the discordant groups (*p*<.01; **Figs 2C**, S6C, Table S8).

**Figure 2.**
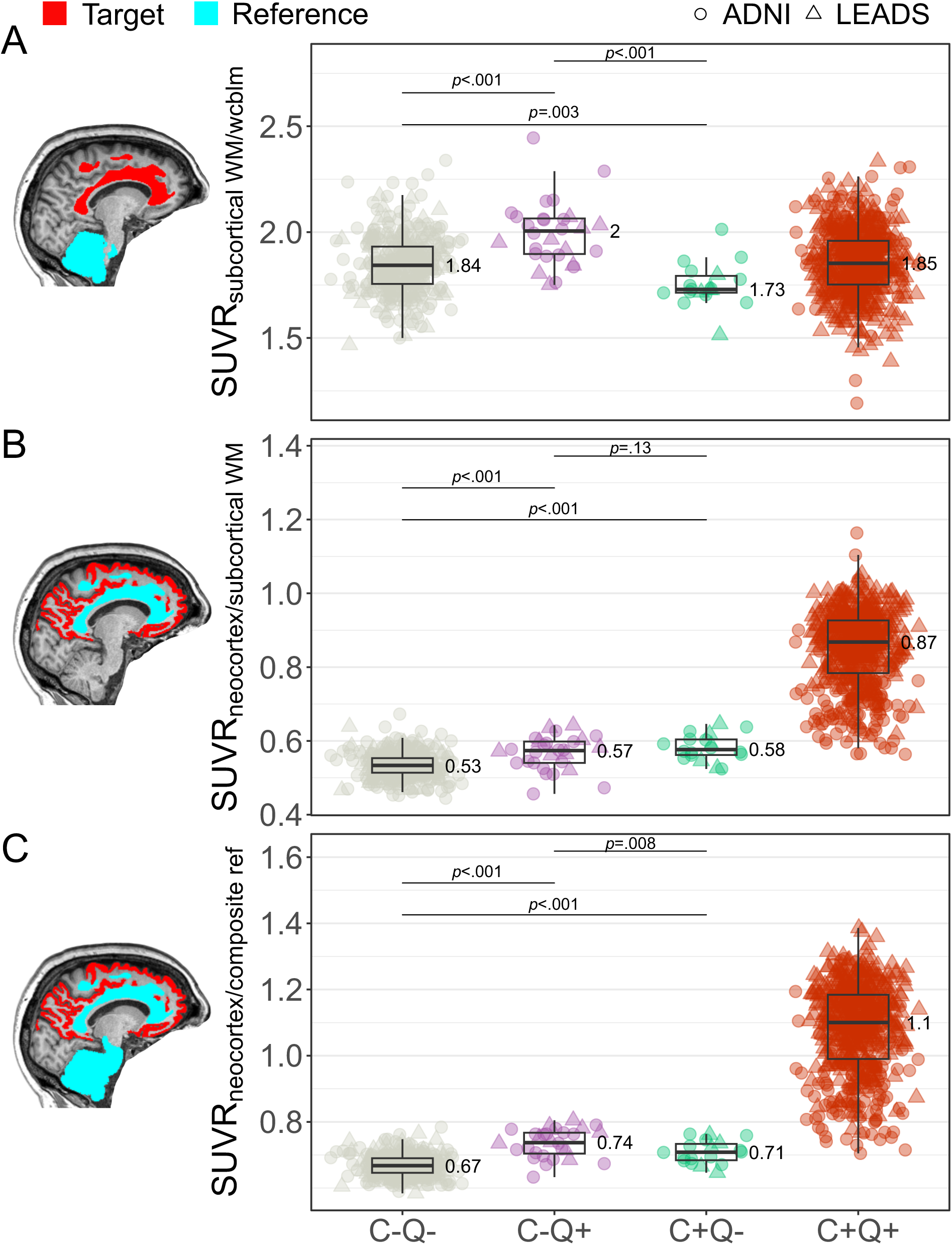
Neocortical amyloid PET signal renormalized by white matter tracer uptake. Scatter plots depict the distribution of florbetaben SUVRs in the (**A**) eroded subcortical white matter, (**B**) neocortex divided by the white matter reference region, and (**C**) neocortex divided by a composite reference region containing the eroded subcortical WM, whole cerebellum, and brainstem. Concordant negative (C-Q-) scans are shown in gray, and concordant positive (C+Q+) scans are in red. Discordant scans are in purple (C-Q+) and green (C+Q-). ADNI and LEADS participants are depicted with circles and triangles, respectively. Median SUVRs are displayed to the right of each group’s distribution. Significance of SUVR ΔEMM across C-Q- and discordant C/Q groups are denoted by *p*-values. Abbreviations: ADNI, Alzheimer’s Disease Neuroimaging Initiative; C, clinical read binary status (positive or negative); ΔEMM, estimated marginal mean difference; LEADS, Longitudinal Early-onset Alzheimer’s Disease Study; PET, positron emission tomography; Q, quantitative binary status (positive or negative); SUVR, standardized uptake value ratio; subcortical WM, subcortical white matter; wcblm, whole cerebellum.

There were few significant volume differences across C/Q groups. TIV and white matter volume were higher in C+Q- compared to C-Q- and C-Q+ (all *p*<.05); Fig S7, Table S9). Exploratory analyses showed that significant differences were largely restricted to subcortical regions; specifically, C-Q+ had lower volume in the hippocampus, amygdala, thalamus, ventral diencephalon, and brainstem compared to C-Q- (Fig S8).

### Tau PET and fluid biomarkers

FTP SUVR in both the entorhinal cortex and temporal metaROI was higher in discordant groups compared to C-Q- (all *p*<.05; Table S10) but was substantially lower than the average level in C+Q+ (**Fig 3**; Fig S9 displays transformed SUVRs found to produce improved model fits in sensitivity analyses).

**Figure 3.**
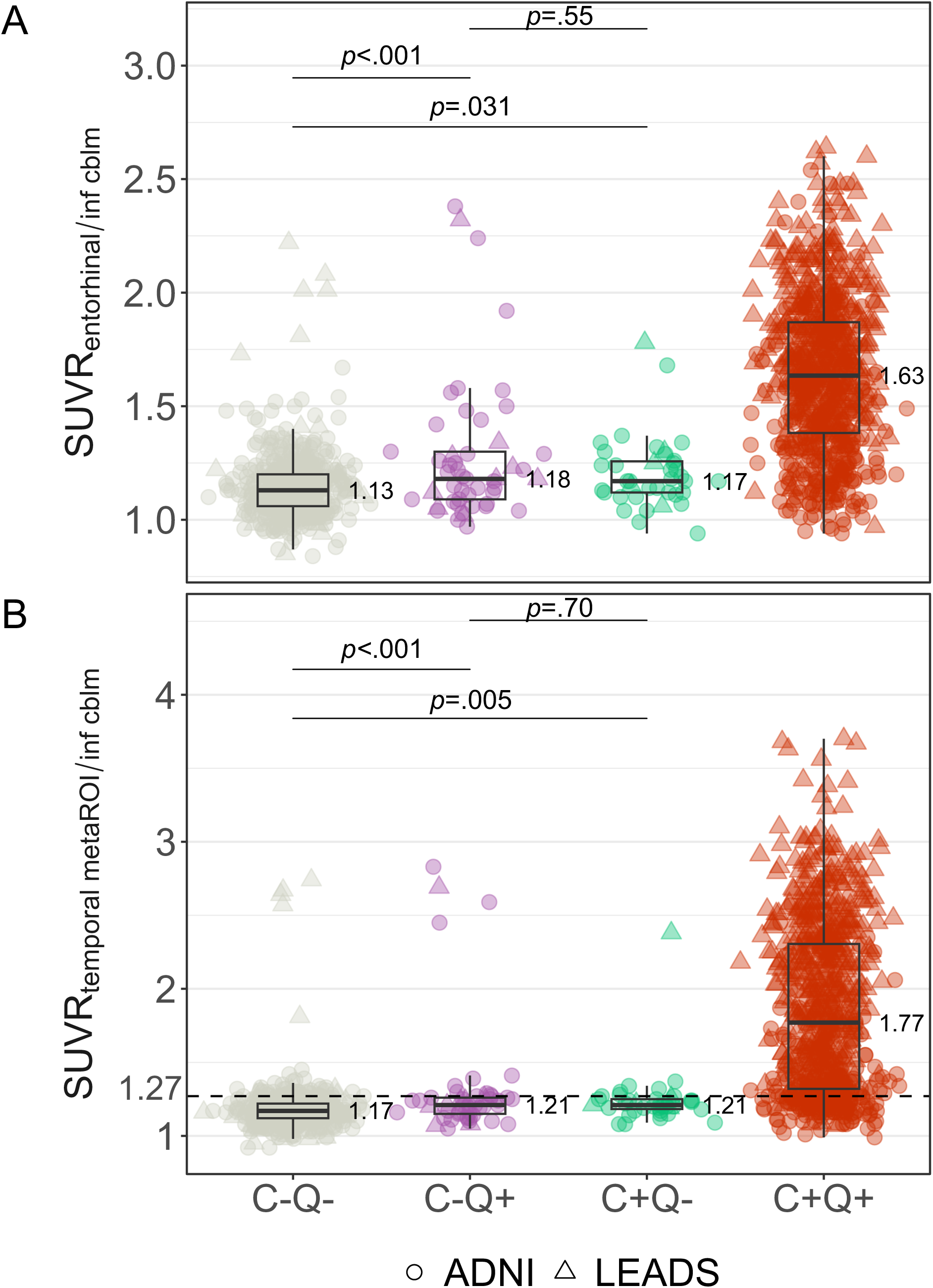
Tau PET signal across C/Q groups. Scatter plots depict the distribution of flortaucipir SUVRs for the (**A**) entorhinal cortex and the (**B**) temporal metaROI. Concordant negative (C-Q-) scans are shown in gray, and concordant positive (C+Q+) scans are in red. Discordant scans are in purple (C-Q+) and green (C+Q-). ADNI and LEADS participants are depicted with circles and triangles, respectively. Median SUVRs are displayed to the right of each group’s distribution. Significance of SUVR ΔEMM across C-Q- and the discordant groups is denoted by *p*-values. Abbreviations: ADNI, Alzheimer’s Disease Neuroimaging Initiative; C, clinical read binary status (positive or negative); ΔEMM, estimated marginal mean difference; inf cblm, inferior cerebellar gray matter; LEADS, Longitudinal Early-onset Alzheimer’s Disease Study; Q, quantitative binary status (positive or negative); ROI, region of interest; SUVR, standardized uptake value ratio.

Discordant groups also showed more abnormal plasma biomarkers than the C-Q- group (**Fig 4**, Table S11). Across assays, biofluids, and cohorts, C-Q+ showed lower Aβ42/40, higher ptau181/Aβ42, and ptau217 biomarkers than C-Q- (all *p*<.05). C+Q- had higher plasma ptau217 (LEADS) and ptau217/nptau217 (ADNI) than C-Q- (both *p*<.05). Ptau217 and ptau217/nptau217 did not significantly differ across discordant groups (both *p*>.1). C-Q+ had higher tTau/Aβ42 and GFAP than C-Q- (both *p*<.05); GFAP and NFL levels did not significantly differ across discordant groups (both *p*>.1; Fig S10).

**Figure 4.**
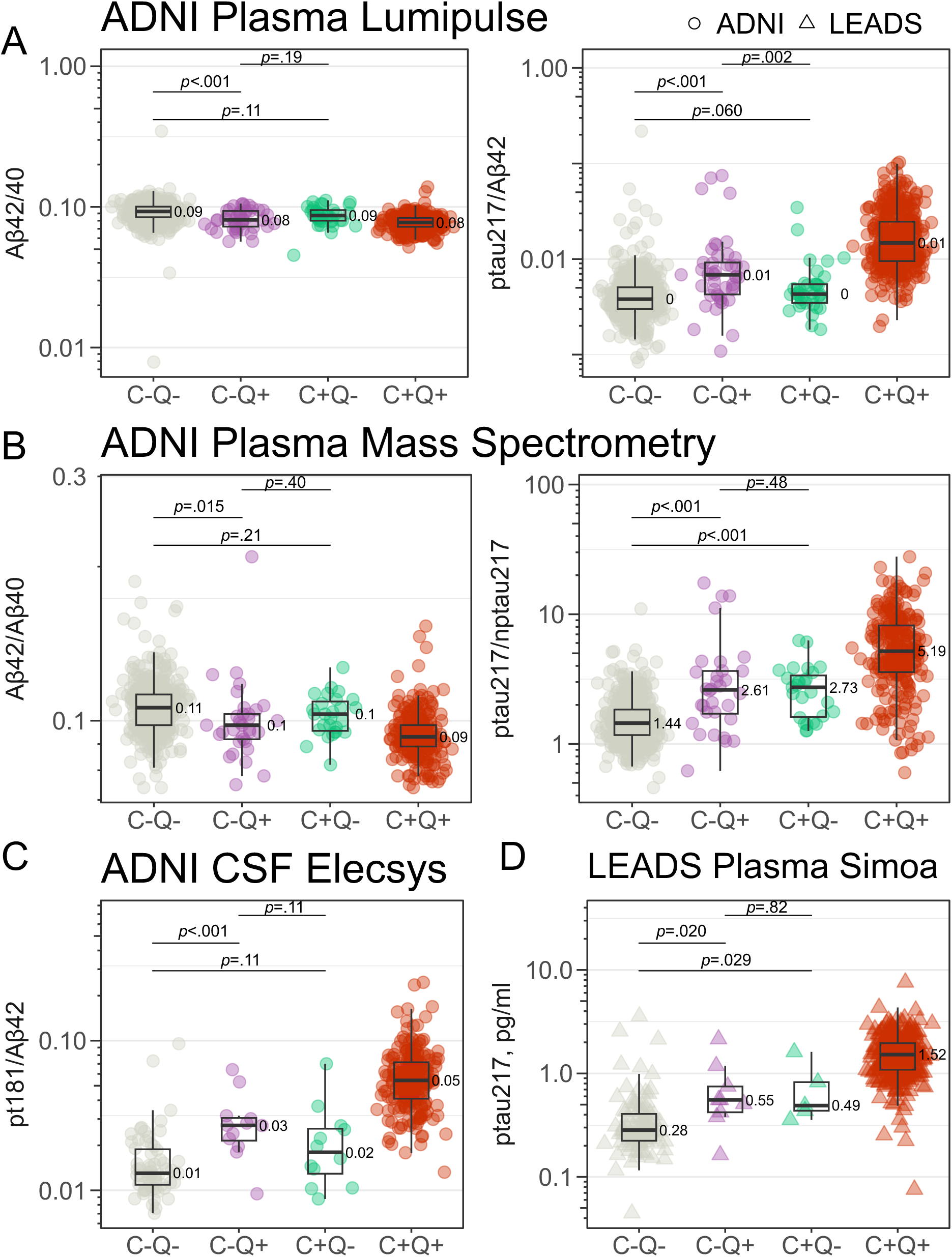
Plasma and CSF characterization. Scatter plots depict distributions of plasma ratios of (**A**) Aβ42/Aβ40 and ptau217/Aβ42 measured with the Fujirebio Lumipulse platform, (**B**) plasma ratios of Aβ42/Aβ40 and ptau217/non-ptau217 measured with the C_2_N Diagnostics mass spectrometry platform, (**C**) CSF ratio of ptau181/Aβ42 measured with the Roche Elecsys platform, and (**D**) ptau217 measured with the ALZpath Simoa assay. Concordant negative (C-Q-) scans are shown in gray, and concordant positive (C+Q+) scans are in red. Discordant scans are in purple (C-Q+) and green (C+Q-). ADNI and LEADS participants are depicted with circles and triangles, respectively. Median levels are displayed to the right of each group’s distribution. Significance of biomarker ΔEMM across C-Q- and the discordant groups is denoted by *p*-values. Abbreviations: Aβ, amyloid-beta; ADNI, Alzheimer’s Disease Neuroimaging Initiative; C, clinical read binary status (positive or negative); CSF, cerebrospinal fluid; ΔEMM, estimated marginal mean difference; ptau, phosphorylated tau; Q, quantitative binary status (positive or negative).

### Longitudinal amyloid PET

Mixed effects models of longitudinal amyloid PET showed that both discordant groups had faster PET signal accumulation than C-Q- and slower accumulation than C+Q+. Mean cortical signal increased in C-Q- by 0.25 CL/year (95% CI, 0.04-0.46), C-Q+ by 1.9 CL/year (95% CI, 1.4-2.4), C+Q- by 1.7 CL/year (95% CI, 0.92-2.4), and C+Q+ by 4.4 CL/year (95% CI, 4.2-4.6). Discordant groups had different accumulation rates than concordant groups (all *p*<.001) but did not significantly differ from each other (**Fig 5A**, Table S12). Effects were consistent when tested with FBB or FBP SUVR_global neocort/subcort WM_ (**Fig 5B-5C**).

**Figure 5.**
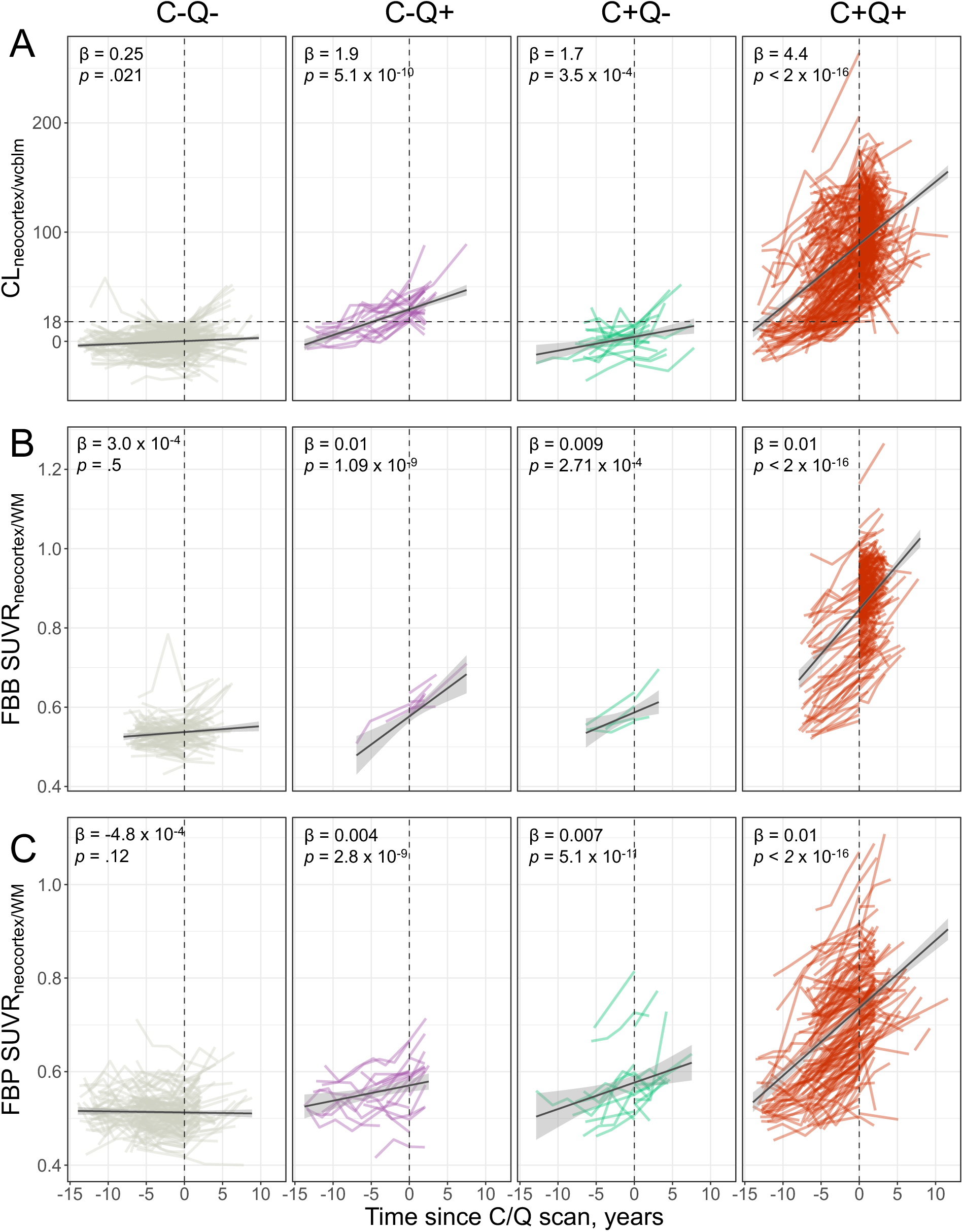
Longitudinal amyloid trajectories. Spaghetti plots depict serial amyloid PET measurements for individuals with longitudinal scans. Time is centered on the age at the C/Q-assessed scan, and plots are displayed per C/Q group with regression lines and linear mixed-effects model results indicating the group-level average amyloid PET slope and significance of effects. Trajectory plots are shown for (**A**) centiloid data, as well as (**B**) FBB and (**C**) FBP SUVR_neocort/WM_. Concordant negative (C-Q-) scans are shown in gray, and concordant positive (C+Q+) scans are in red. Discordant scans are in purple (C-Q+) and green (C+Q-). Abbreviations: C, clinical read binary status (positive or negative); FBB, florbetaben; FBP, florbetapir; PET, positron emission tomography; Q, quantitative binary status (positive or negative); SUVR_neocort/WM_, global neocortical SUVR divided by white matter.

### Neuropathology

Of 1852 participants, 67 (3.6%) came to autopsy, including 3 of 118 (2.5%) discordant participants (mean 1.1 years after C/Q scan). Two of three C-Q- cases showed moderate-to-high AD neuropathologic changes (ADNC), and 57 of 61 C+Q+ showed high ADNC. Two discordant cases showed high AD neuropathologic changes (ADNC) and one showed no ADNC (Table S13). Of the two decedents with high ADNC, one (C-Q+) was a false negative clinical read (**Fig 6A**), and the other (C+Q-) was false negative quantitation (**Fig 6B**). The third case (C+Q-) was a false positive clinical read in an individual with primary age-related tauopathy and severe arteriolosclerosis (**Fig 6C**).

**Figure 6.**
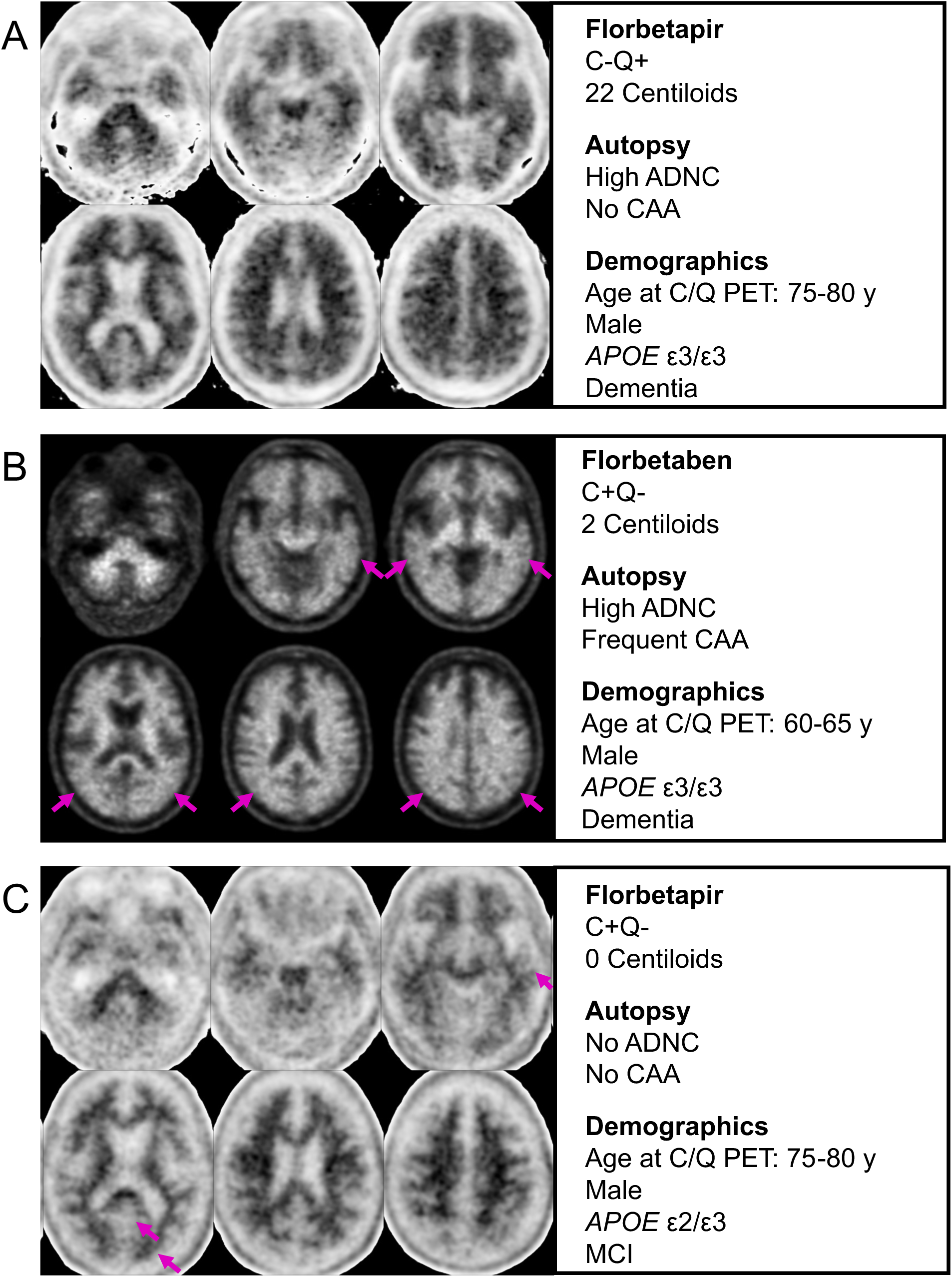
Amyloid PET scans for C/Q discordant decedents with autopsy data. Multislice depiction of amyloid PET signal for (**A**) participant 1, (**B**) participant 2, and (**C**) participant 3. Images are shown using the color scales specified in the tracers’ FDA prescribing information, to reflect the conditions under which visual readers interpreted the scans. Slices were selected to show the regions referenced for interpretation and highlight areas with visibly evident tracer uptake. Pink arrows indicate areas where clinical readers noted tracer uptake. Clinical read and quantitation, autopsy findings, and demographics are noted to the right of each image. The scan in panel B may have been classified Q- due to high radiotracer uptake in the cerebellar reference region. Abbreviations: ADNC, Alzheimer’s disease neuropathologic change; *APOE*, apolipoprotein E; C, clinical read binary status (positive or negative); CAA, cerebral amyloid angiopathy; PET, positron emission tomography; Q, quantitative binary status (positive or negative).

## Discussion

In this study we examined imaging, demographic, fluid biomarker, and neuropathologic associations with C/Q status to characterize participants for whom visual read and quantitation of amyloid PET resulted in discordance. We found that quantitatively, all discordant cases had low-to-moderate amyloid PET signal. Discordance was more prevalent in cognitively unimpaired and MCI (8%) than dementia participants (3%). Women and *APOE-*ε4 carriers were twice as likely to be C-Q+ than C+Q-. Our results suggest that discordance can be due to imaging factors, like white matter binding, but in many cases it likely represents early pathology, as shown by converging evidence from regional SUVR comparisons, intermediate CL, complementary fluid and tau PET biomarkers, and longitudinal amyloid PET quantitation.

Patterns of tracer binding produced distinct associations with visual-quantitative discordance. First, focal uptake outside the centiloid mask, especially in occipital and temporal regions (lateral occipital, cuneus, pericalcarine, lingual, fusiform), yielded C+Q- scans. A prior study of challenging amyloid scans^9^ and the AMYPAD recommendations for clinical usage of Centiloids^16^ have suggested that centiloid quantitation could miss atypical distributions of amyloid PET signal, however this has been underacknowledged in several recent studies of visual-quantitative discordance. Second, high white matter signal spillover into the centiloid mask yielded C-Q+ classifications, while low white matter signal was associated with C+Q- status. Dividing neocortical SUVR by white matter SUVR reduced the influence of white matter spillover, producing neocortical signals that were similar between the C/Q discordant groups. Our white matter binding results are corroborated in two previous studies, including a multicenter examination of [^18^F]flutemetamol PET (n=9 cohorts, 2770 images)^17^ and a study of Elenbecestat trial participants (n=3232)^35^. This suggests white matter signal partially contributes to cortical SUVR and its Centiloid translation, and thus differences in white matter binding can yield C/Q discordance. Specifically, high white matter binding may both inflate CL values and maintain a strong contrast between the cortex and white matter, yielding a C-Q+ scan. Conversely, lower white matter binding may reduce white matter contributions to cortical SUVR, leading to a C+Q- scan even with mild cortical binding.

Acknowledging that technical factors may in some cases confound PET interpretation, in many cases C/Q discordance may represent early amyloid pathology. In the discordant groups, white matter-adjusted neocortical SUVRs, ptau217 plasma biomarkers, and tau PET signal were on average elevated compared to C-Q-. Further, analysis of longitudinal amyloid PET showed that discordant cases accumulate amyloid faster than C-Q-, including when using white matter as the reference region. Finally, two of three discordant participants with autopsy data in our study had high AD neuropathologic changes around a year after their C/Q scans, despite having low quantitation. This reflects prior findings that amyloid PET is sensitive to moderate-to-high neuropathology^29^, and further it illustrates that quantitation can misrepresent even advanced pathology. Our findings are aligned with those from the multicenter flutemetamol study, which used cognitive follow-up to show that discordant participants progressed to AD dementia more often than concordant negative individuals^17^. Based on these lines of converging evidence, C/Q discordance is in many individuals likely a signal of emergent amyloid pathology, and may even represent established pathology for some scans. This points to a need for regularly using both visual read and quantitation in clinical workflows, as suggested by recent updates to amyloid PET tracer labels. Our longitudinal amyloid PET results also confirmed that these discordant classifications were not a random error, as in many cases these individuals seem to be accumulating amyloid^36,37^.

*APOE*-ε4 genotype differs across C/Q discordant groups in our study and others, however the direction of associations varies by study. For instance, the 1Florida ADRC study found ε4 noncarriers were 1.3 times more frequent in visually positive/quantitatively negative than in visually negative/quantitatively positive (aligned with our results)^38^, while ε4 noncarriers from the multisite flutemetamol study were 2.7 times more prevalent in visually negative/quantitatively positive compared to visually positive/quantitatively negative^17^. This suggests a potential disparity that may be explained by different spatial distributions of amyloid between ε4 carriers and noncarriers. *APOE*-ε4 noncarriers show more amyloid tracer binding in posterior regions^39^ and higher rates of cerebral amyloid angiopathy (CAA)^40^, both of which could yield an amyloid-positive classification by visual interpretation. However, because the centiloid mask excludes the occipital cortex, signal from this region is not included in quantitation, thus individuals with a posterior-predominant pattern of amyloid deposition may have low CL levels and receive a C+Q- classification (shown in Fig S3-S5). This was demonstrated in autopsy Participant 2, who showed posterior-predominant uptake by clinical read (**Fig 6B**), quantitation of 2 CL, and frequent CAA (Table S13).

The sex differences we observed across C/Q discordant groups are consistent with previous literature. Female participants were classified as visually negative/quantitatively positive more often than visually positive/quantitatively negative in the Imaging Dementia– Evidence for Amyloid Scanning (IDEAS) cohort (53% vs. 41%)^10^, 1Florida cohort (59% vs. 46%)^38^, and the Elenbecestat trial cohort (68% vs. 41%)^35^. The authors of the Elenbecestat study^35^ explain this sex disparity by suggesting that because female individuals tend to have higher white matter binding, they are more likely to be classified as visually negative/quantitatively positive compared to males. However, this explanation is not reflected in the white matter binding results of the current study. Although female participants in ADNI and LEADS comprised 60% of C-Q+ vs. 32% of C+Q-, we found no significant white matter binding differences between males and females, both across the whole cohort and within each C/Q group (Fig S11, Table S14). More broadly, there were no significant sex differences in demographic or clinical variables in this cohort, or in the C/Q status relationships with TIV or amyloid uptake (Table S14). More work is needed to explain imaging features and pathways that may underlie the sex disparity in discordant C/Q classifications.

This study has several strengths. Protocols were implemented to produce lower visual-quantitative discordance rates (6%) than in previous studies (15-18%)^10,17,38^. Clinical reads combined visual reads with quantitative support to determine amyloid status, and standardized visual reads and consensus procedures reduced misclassification of ambiguous scans. Visual readers also completed amyloid PET interpretation training on challenging scans beyond the manufacturer’s requirements using in-house data sets. Our study is distinct from other discordance studies because we show that even with quantitation-supported clinical reads and highly trained readers, discordance still occurs in a small proportion of cases. We also minimized classification errors by applying unified quantitative methods, including MRI-based quantitation to improve delineation of gray matter and white matter, and excluding scans with anatomical differences that could induce errors in quantitation. Multimodal datasets, including neuropathology in three participants, provided complementary evidence that C/Q discordance is likely an indicator of early pathology. Study limitations should also be noted. The low discordance rates observed here may not generalize to clinical settings, where quantitation errors due to technical factors may be more frequent and visual reads are performed by less experienced clinicians. Relatively small discordant samples limited our models to group-level tests without demographic/clinical covariates. CSF, plasma, and neuropathology data were limited in this cohort, and substantial variability in biomarker levels within even the discordant C/Q groups limits the application of our results at the individual level. However, imaging, demographic and biomarker/cognitive characteristics have shown consistent associations with visual-quantitative discordance patterns across several studies, suggesting these factors could inform clinical interpretations.

In conclusion, although C/Q classification can in some cases be influenced by differential patterns of cortical amyloid deposition and white matter spillover, C/Q discordance in many individuals may represent emergent amyloid pathology. Visual interpretation without corresponding quantitation could affect clinical diagnosis disproportionately for C-Q+ patients, a group largely comprising women and *APOE*-ε4 carriers. Collectively, our data support the utility of visual reads combined with quantitation for amyloid PET interpretation in clinical practice, observational research studies and clinical trials.

## Acknowledgments

Life Molecular Imaging and Avid Radiopharmaceuticals enabled the use of florbetaben and flortaucipir, respectively, but did not provide direct funding and were not involved in data analysis or interpretation. MBH is supported by NIA/NINDS K00AG097172. GDR is supported by NIA R35AG072362 and NIA P30AG062422. CW is supported by NIH/NIA K23AG093166. LEADS (LGA, MCC, BCD, GDR) is supported by NIH/NIA U01-AG6057195, R56-AG057195, Alzheimer’s Association AARG-22-926940, Alzheimer’s Association LDRFP21-818464, Alzheimer’s Association LEADS GENETICS19-639372. NACC is funded by the National Institute on Aging (NIA; U24AG072122). Data collection and sharing for ADNI was funded by the Alzheimer’s Disease Neuroimaging Initiative (ADNI; National Institutes of Health Grant U01 AG024904) and DOD ADNI (Department of Defense award number W81XWH-12-2-0012). ADNI is funded by the National Institute on Aging, the National Institute of Biomedical Imaging and Bioengineering, and through generous contributions from the following: AbbVie, Alzheimer’s Association; Alzheimer’s Drug Discovery Foundation; Araclon Biotech; BioClinica, Inc.; Biogen; Bristol-Myers Squibb Company; CereSpir, Inc.; Cogstate; Eisai Inc.; Elan Pharmaceuticals, Inc.; Eli Lilly and Company; EuroImmun; F. Hoffmann-La Roche Ltd and its affiliated company Genentech, Inc.; Fujirebio; GE Healthcare; IXICO Ltd.; Janssen Alzheimer Immunotherapy Research & Development, LLC.; Johnson & Johnson Pharmaceutical Research & Development LLC.; Lumosity; Lundbeck; Merck & Co., Inc.; Meso Scale Diagnostics, LLC.; NeuroRx Research; Neurotrack Technologies; Novartis Pharmaceuticals Corporation; Pfizer Inc.; Piramal Imaging; Servier; Takeda Pharmaceutical Company; and Transition Therapeutics. ADNI and LEADS data are disseminated by the Laboratory for Neuro Imaging at the University of Southern California.

## Author Contributions

MBH, GDR, and RLJ contributed to the conception and design of the study. All authors contributed to the acquisition of data; MBH and RLJ contributed to data analysis. MBH, RLJ, and GDR contributed to drafting the text and/or preparing figures. All authors approved the final version of the manuscript.

## Data Availability

The anonymized data that support the findings of this study are available on request from the LEADS data core (https://leads-study.medicine.iu.edu/researchers/leads-datarequest-application/) and the ADNI website (https://adni.loni.usc.edu/).

