## Supplementary for "Amyloid PET Status Defined by Clinical Read versus Centiloid Quantitation: Discordance as an Indicator of Emergent Pathology"

### Supplementary Materials



*Supplementary Methods* ... *3*

- Medical history of cardiovascular disease or tobacco use/substance use disorder ... 3
- Harmonizability assessment of ADNI and LEADS magnetic resonance imaging (MRI)-guided positron emission tomography (PET) processing pipelines ... 3
- Amyloid PET positivity based on clinical read (C) ... 3
- Amyloid PET positivity from MRI-based quantitation (Q) ... 4
- Fluid biomarker measurement ... 4
- Neuropathology ... 5
- Statistical Analysis ... 5

*Table S1. C/Q status alterations after consensus read and MRI-based quantitation* ... *8*

*Table S2. Age at amyloid PET scan across C/Q groups* ... *8*

*Table S3. Frequency of female sex, APOE ε4 carriage, cognitive impairment, comorbidities, amyloid tracer usage, and tau PET/biofluid data availability across C/Q groups* ... *9*

*Table S4. MMSE comparison across C/Q groups* ... *10*

*Table S5. Neocortical amyloid burden comparisons across C/Q groups* ... *10*

*Table S6. Comparison of amyloid tracer binding in the non-centiloid cortical mask across C/Q groups* ... *10*

*Table S7. Comparison of amyloid tracer binding in the subcortical white matter, occipital cortex, and corpus callosum across C/Q groups* ... *11*

*Table S8. Neocortical amyloid burden renormalized by subcortical white matter and composite reference: comparisons across C/Q groups* ... *11*

*Table S9. Volume comparison of centiloid mask, total intracranial volume, subcortical white matter, occipital cortex, and corpus callosum across C/Q groups* ... *12*

*Table S10. Tau burden comparisons in entorhinal cortex and temporal metaROI across C/Q groups* ... *12*

*Table S11. Fluid biomarker comparisons across C/Q groups* ... *13*

*Table S12. Longitudinal amyloid trajectories across C/Q groups* ... *14*

*Table S13. Postmortem neuropathology severity* ... *15*

*Table S14. Sex interactions with total intracranial volume and amyloid SUVR of neocortex, subcortical white matter, occipital cortex, corpus callosum across C/Q groups* ... *16*

*Figure S1. Harmonizability of ADNI and LEADS PET processing methods.* ... *17*

*Figure S2. Distribution of C/Q classifications across different positivity thresholds.* ... *18*

*Figure S3. Amyloid tracer uptake in the global neocortex. ... 19*

*Figure S4. Florbetaben uptake in the non-centiloid neocortex and subcortical regions. ... 20*

*Figure S5. Florbetapir uptake in the non-centiloid neocortex and subcortical regions. ... 21*

*Figure S6. Neocortical florbetapir PET signal renormalized by white matter tracer uptake. ... 22*

*Figure S7. Volume comparisons across C/Q groups. ... 23*

*Figure S8. Regional volume comparisons across C/Q groups. ... 24*

*Figure S9. Tau PET signal across C/Q groups. ... 25*

*Figure S10. Plasma characterization across C/Q groups. ... 26*

*Figure S11. Sex-by-C/Q interaction effects on regional amyloid tracer uptake. ... 27*

*References ... 28*

### Supplementary Methods

#### *Medical history of cardiovascular disease or tobacco use/substance use disorder*

Current and past medical histories were acquired during standardized clinical assessments administered through the Longitudinal Early-onset Alzheimer’s Disease Study (LEADS) and Alzheimer’s Disease Neuroimaging Initiative (ADNI) protocols. Data for analysis were obtained from the ADNI initial health assessment and recent medical history tables, as well as from the LEADS initial health assessment and subject health history tables. Conditions were determined to be related to cardiovascular disease if they were classified as such by the examining clinician. These conditions included aneurysm, cardiac ablation surgery, angina, aortic disease, arrhythmia, atrial fibrillation/flutter, atherosclerosis, atrioventricular/bundle branch/bifascicular/heart block, bradycardia, cardiac/congestive heart failure, coronary artery bypass graft, cardiomegaly, cardiac bypass, cardioversion, artery/vein angioplasty or occlusion, carotid artery/renal artery/mitral valve stenosis, chronic obstructive pulmonary disease, venous insufficiency/stasis, deep vein thrombosis, diabetic neuropathy, diabetes, hypercholesterolemia, hyperlipidemia, hypertension, myocardial infarction, cardiac valve replacement, insulin resistance, ischemic stroke, pacemaker placement, peripheral vascular disease, ventricular dysfunction, pulmonary embolism, simvastatin usage, stent placement, or transient ischemic attack. Participants were considered to have cardiovascular disease if they had any history of the conditions listed. Participants were classified as having a history of tobacco use or substance use disorder if they reported any history of smoking, use of cocaine or heroin, or overuse/dependence on alcohol or cannabis usage.

#### *Harmonizability assessment of ADNI and LEADS magnetic resonance imaging (MRI)-guided positron emission tomography (PET) processing pipelines*

To assess whether ADNI and LEADS processing pipelines yield comparable quantitation, scans from ADNI available through March 2026 (n=700 amyloid PET from 449 participants, n=142 tau PET from 115 participants) were reprocessed and requantified using the LEADS pipeline. Global neocortical amyloid standardized uptake value ratios (SUVRs) were calculated using both the whole cerebellum and composite reference regions, and centiloids were calculated using previously published transformation equations[1]. Entorhinal cortex and temporal metaROI tau SUVRs were calculated using the inferior cerebellar gray matter reference region. $R^2$ and intraclass correlation metrics were used to assess the correlation of LEADS-processed with ADNI-processed quantitative values.

#### *Amyloid PET positivity based on clinical read (C)*

Amyloid PET scans underwent clinical evaluation of positivity by an expert team of physicians at UCSF. All readers complete the manufacturers’ visual reader training for the FDA-approved amyloid PET radiotracers (FBP, FBB). Additionally, all readers complete in-house visual reader training for all radiotracers, performing blinded visual reads on a set of at least 30 unique scans per radiotracer that is enriched with visually borderline/challenging scans, with subsequent comparison of their reads to expert consensus reads. Most readers have years of experience performing visual interpretations of amyloid PET scans.

The clinical read process incorporates visual reads supported by quantitation[2,3]. Blind to participants’ clinical factors, demographics, and quantitation, readers first assign a scan’s binary amyloid status as positive if 1) florbetaben (FBB) gray matter signal equals or exceeds white matter signal in the temporal, frontal, posterior cingulate/precuneus, and/or parietal regions, 2) florbetapir (FBP) gray-white matter contrast is reduced in ≥2 areas or gray matter signal clearly exceeds white matter signal in ≥1 area, or 3) flutafuranol (FFN) gray matter signal exceeds white matter signal in ≥1 area larger than a single cortical gyrus on multiple scan slices. The

FBB and FBP read protocols reflect FDA-approved methods, and the FFN criterion reflects methodology previously applied for $^{11}C$-Pittsburgh Compound B, a tracer that is highly analogous to FFN[4,5]. Readers then compare the visual amyloid status to the scan’s PET-only quantitation[2]. Quantitative positivity requires a neocortical SUVR exceeding a tracer-specific threshold (FBB=1.12, FBP=1.17, FFN=1.14). If the blinded visual read and quantitation are concordant, and the reader has high confidence in the interpretation of the scan, then the final read as V+/Q+ or V-/Q- is assigned. In other cases, a consensus visual interpretation is used to assign the final visual read. Scans undergo consensus review if 1) the visual read and quantitative amyloid statuses are discordant or 2) the reader deems the scan ambiguous even with visual/quantitation congruence. Consensus reads involve at least one additional expert reader blinded to the previous read and participant characteristics.

For cognitively impaired participants in LEADS, clinical reads of amyloid scans have been performed prospectively since study inception[6]. For ADNI, amyloid visual reads were completed either 1) retrospectively for inclusion in a cross-sectional study[3] of ADNI-2 and ADNI-3 participants with mild cognitive impairment (MCI) or dementia onset after age 65, or 2) prospectively in cognitively impaired and unimpaired participants since the start of ADNI4 in 2023.

#### *Amyloid PET positivity from MRI-based quantitation (Q)*

For this study we defined quantitative amyloid PET positivity with MRI-based centiloids, using a positivity threshold that was identified in a previous meta-analysis of nearly 50,000 amyloid PET scans[7]. Briefly, Gaussian mixture modeling was applied separately in 53 cohorts to define cohort-specific positivity thresholds (mean + 2 SD of the first gaussian), and then meta-regression was used to estimate a mean positivity threshold of CL≥18 which we applied to the current analyses. Table S1 shows discordance rates across the C/Q classification procedure; visual reads blind to all quantitation produced 7% discordance with MRI-based quantitative amyloid status, and the clinical read process that incorporated quantitation reduced discordance to 6%. We also determined whether discordance rates were dependent on the CL threshold by reclassifying the sample with a second autopsy-confirmed threshold of 24 CL used in a prior study of visual-quantitative discordance[8].

#### *Fluid biomarker measurement*

##### ADNI plasma and cerebrospinal fluid (CSF): Fujirebio Lumipulse, C2N Precivity mass spectrometry, and Roche Elecsys platforms

Full procedures for plasma and CSF collection and biomarker measurement are described in the ADNI4 Manual v2.0 (ADNI4_Procedures_Manual_v2.0.pdf), the plasma and CSF methods reports (ADNI_UPENN_PLASMA_FUJIREBIO_QUANTERIX_METHODS.pdf, ADNI_C2N_PRECIVITYAD2_PLASMA_METHODS.pdf, and UPENNBIOMK_ROCHE_ELECSYS_METHODS.pdf, respectively), and in the ADNI Biomarker Core 2024 review[9]. Plasma and CSF samples were collected under fasting conditions (6 or more hours with only water intake beforehand).

Blood samples were collected in EDTA collection tubes, centrifuged at 1,500xg for 15 minutes to produce plasma, frozen at -80°C, and shipped to the University of Pennsylvania and $C_2N$ Diagnostics for analysis. At the University of Pennsylvania, plasma samples were analyzed on the Fujirebio Lumipulse G1200 automated immunoassay platform, run in singlicate and quantified using Fujirebio chemiluminescence immunoassay reagents in individual test cartridges for amyloid-beta (Aβ)42, Aβ40, phosphorylated tau-217 (ptau217), neurofilament light chain (NfL) and glial fibrillary acidic protein (GFAP). Quality control samples of residual plasma from participants with and without abnormal ptau181 and Aβ42/40 values were included in each analytical run. Run-to-run precision was performed across all biomarkers for two plasma pools;

precision ranged from 5.1-5.4% for Aβ42, 3.7-4.2% for Aβ40, 6.2-9.9% for ptau217, 1.8-3.9% for NfL, and 2.4-6.5% for GFAP. Lot-to-lot reagent performance was documented for ptau217, NfL and GFAP since two reagent lots were used for ptau217 measurement. $R^2$ values were 0.989, 0.9819, and 0.985 for ptau217, NfL, and GFAP when comparing the two lots (n=84 samples for ptau217 analysis, n=70 samples for NfL and GFAP analysis). At $C_2N$, the Precivity AD2 chemiluminescent immunoassay panel was used to measure Aβ42, Aβ40, ptau217, and nptau217, and the Precivity ApoE proteotype assay was used to obtain *APOE* genotype. Aβ42 and Aβ40 were measured with an immunoprecipitation-mass spectrometry workflow, while ptau217 and nptau217 were enriched with immunoprecipitation and then measured with liquid-chromatography-mass spectrometry. Assays were analyzed on Waters Acquity M-Class liquid chromatography units interfaced with Thermo Fusion Lumos Tribrid mass spectrometers. APS2 values were calculated as reported in a previous publication[10].

CSF samples were collected via lumbar puncture in polypropylene collection tubes, frozen at -80°C, and shipped to the University of Pennsylvania for analysis. Roche Elecsys immunoassays were used to measure Aβ42, ptau181, and tTau, with samples analyzed in singlicate on an automated Elecsys cobas e 601 instrument. Samples from ADNI 1/GO/2 were run in a single batch, and samples from ADNI3 were run over four subsequent batches using a new lot rollover protocol with repeated analysis of quality control samples to mitigate batch effects. Assay precision performance was documented using a pool of residual ADNI CSF samples with and without AD pathology.

##### LEADS plasma: ALZpath Simoa platform

Plasma biomarker assays are run in the National Centralized Repository for Alzheimer’s Disease and Related Dementias (NCRAD) Biomarker Assay Laboratory (BAL). Each assay plate or run is balanced on age, gender, and collection visit for longitudinal samples. Plasma samples are centrifuged at 10,000xg for 5 minutes prior to analysis. Each sample run on the Quanterix is processed in duplicate starting with dilution with kit specific diluent per the manufacturer’s instructions on a Tecan Fluent 1080 automated liquid handler. ptau217 is analyzed utilizing Alzpath kits on a Quanterix Simoa HD-X. Manufacturer provided quality control (QC) samples are used to verify results meet quality criteria for analytical performance provided by the manufacturer as well as lab specific expectations. Pooled plasma reference (PPR) samples are analyzed on each plate to monitor assay performance in the laboratory. Lot-to-lot bridging is performed by NCRAD BAL for all Quanterix assays to ensure comparability between studies by detecting and controlling for changes in kit performance due to lot.

#### *Neuropathology*

Neuropathology data for C/Q discordant ADNI and LEADS decedents who consented to neuropathologic assessment were included in the study. Pathological lesions in the brain are assessed using the National Institute on Aging-Alzheimer’s Association guidelines for neuropathologic evaluation of AD[11]. ADNI neuropathologic data are captured in the format of the National Alzheimer’s Coordinating Center Neuropathology Data Form, Version 10 or 11. Variables that were reported include ADNC rating, Thal stage[12], Braak stage[13], Consortium to Establish a Registry for Alzheimer’s Disease (CERAD) diffuse plaques rating[14], CERAD neuritic plaques rating[15], and cerebral amyloid angiopathy rating[16,17].

#### *Statistical Analysis*

Because we hypothesized that C/Q discordance indicates emergent amyloid pathology, all analyses tested pairwise comparisons of C-Q+, C+Q-, and C-Q-; C+Q+ data are plotted on all figures to illustrate values of unambiguously positive amyloid PET scans, but are not included in statistical models.

Participant and scan characteristics were summarized per C/Q status, using mean and standard deviation (SD) values to describe continuous variables and sample numbers to describe categorical variables. We used linear regression to test whether C/Q groups differed by age at PET scan (Age ~ C/Q status) and Mini Mental State Examination (MMSE). LEADS has a younger cohort than ADNI due to its specific inclusion of patients with early-onset Alzheimer’s disease (AD); to control for study-specific differences in age, we tested age models separately per cohort. We used logistic regression to test group differences in rates of cognitive impairment (MCI/dementia), Clinical Dementia Rating (CDR) global score ≥1, *APOE*-ε4 carriership, female sex, history of cardiovascular disease or tobacco use/substance use disorder (Supplementary Methods), use of FBP or FBB, and visual read consensus required across C/Q groups. Models tested each clinical characteristic separately, specifying the clinical characteristic as the outcome and the C/Q group as the predictor (e.g., *APOE* ~ C/Q status). Distributions of cognitive status and PET tracer variables differ between ADNI and LEADS due to study design differences across cohorts, so associations of these factors with C/Q status must be interpreted within the context of the studies. LEADS does not have amyloid PET visual reads for cognitively unimpaired participants and exclusively collects FBB scans, so ADNI is the only source of unimpaired participants and other amyloid tracers (FBP, FFN) in the current analysis. Because few discordant scans were collected with FFN (n=4 total), we restricted the amyloid tracer model (tracer ~ C/Q status) to FBB and FBP scans. For all models, we tested differences across each pair of C/Q groups, and applied the Benjamini-Hochberg procedure to control for inflated Type I error across the pairwise tests. Significance was defined with an FDR corrected two-sided $\alpha<.05$.

Linear regression tested whether patterns of amyloid tracer uptake and atrophy could affect quantitative amyloid status. We first examined group differences in centiloid values using data from all three amyloid tracers, specifying centiloids as a continuous outcome and C/Q status as a categorical predictor (CL ~ C/Q status). The same model was applied to FBB and FBP separately ($SUVR_{\text{global neocort/cblm}}$ ~ C/Q status) to test whether effects were consistent across tracers, and to the occipital cortex SUVR to test whether signal in atypical regions is elevated in C+Q- cases[18]. Signal from adjacent regions could spill into the global neocortex and artificially increase/decrease centiloids (i.e., produce partial volume effects). To test the potential role of partial volume effects, we applied the SUVR ~ C/Q model to the mask outside the global neocortex and subcortical structures including the white matter and corpus callosum. We confirmed potential white matter partial volume effects by retesting the global neocortical SUVR model using a white matter reference region ($SUVR_{\text{global neocort/subcort WM}}$). FFN was not evaluated separately due to small cell sizes (n=76 total; 0 C-Q+, 3 C+Q-). Atrophy can contribute to partial volume effects by reducing the volume included in cortical or reference regions, and it can attenuate PET signal by reducing tracer delivery via low blood flow in the atrophied area[19]. We assessed whether regional volume could explain PET signal differences across C/Q groups, including total intracranial volume (TIV) as a covariate (volume ~ C/Q status + TIV). Covariates were otherwise excluded due to the unbalanced sample structure. Per model, estimated marginal means were compared across three C/Q status pairs and the Benjamini-Hochberg procedure adjusted for inflated Type I error across pairwise tests. We conducted pre-specified exploratory analyses including each bilateral regional SUVR and volume as a separate outcome, to identify individual regions across the brain that showed differences between C/Q groups. Models were specified as described above, and false discovery rate corrections were applied across regions within the global neocortex (20 regions x 3 pairwise tests=60) and the non-centiloid cortical and subcortical regions (30 regions x 3 pairwise tests=90).

We also tested C/Q group differences in other biomarkers of AD pathophysiology: tau PET and fluid biomarkers. Tau PET outcomes included entorhinal and temporal metaROI SUVR evaluated in separate models. Plasma biomarker models were tested separately to control for measurement differences across cohort and assay. For all linear regression models, outcomes were defined continuously and the predictor included C/Q status defined categorically (e.g., tau SUVR ~ C/Q status). Fluid biomarkers were logarithm-transformed and tau SUVRs were $1/(SUVR)^3$ transformed to improve model fit; logarithm-transformed effects were back-transformed for interpretation. Pairwise comparisons and Type I error adjustment were described above.

Lastly, we compared longitudinal amyloid trajectories across C/Q groups to determine whether discordant cases continued developing pathology. Linear mixed effects models with a random intercept effect per participant were applied to longitudinal amyloid data, specified as CL ~ (time) + (time x C/Q status) + (participant ID random intercept). Since amyloid PET scans both before and after the C/Q scan were included, we centered the time variable on the participant’s age at the C/Q scan. Time and time-by-C/Q status effects were estimated with reference to C-Q- participants.

Analyses were performed in R version 4.5.1, using the packages stats (4.5.1), emmeans (1.11.2), lme4 (1.1-37), and pROC (1.19.0) to perform regression modeling, calculate differences in estimated marginal means, conduct ROC analysis, and test longitudinal mixed effects models, respectively. Graphs were generated using ggplot2 (4.0.3), ggseg (1.6.5), and ggsankey (0.0.99999), and tables were generated using gt (1.0.0) and gtsummary (2.4.0).

**Table S1. C/Q status alterations after consensus read and MRI-based quantitation**

| C/Q classification changes post-consensus | | | C/Q classification changes post-MRI quantitation | | |
|---|---|---|---|---|---|
| Initial read<br>*PET-only Q* | C read<br>*PET-only Q* | N | C read<br>*PET-only Q* | C read<br>*MRI-guided Q* | N |
| | | 679 | | C-Q- | 663 |
| -/- | +/- | 4 | -/- | C-Q+ | 34 |
| -/+ | -/+ | 54 | -/+ | C-Q+ | 31 |
| -/+ | +/+ | 6 | -/+ | C-Q- | 27 |
| +/- | +/- | 84 | +/- | C+Q- | 45 |
| +/- | -/- | 18 | +/- | C+Q+ | 43 |
| +/+ | +/+ | 963 | +/+ | C+Q+ | 961 |
| +/+ | -/+ | 4 | +/+ | C+Q- | 8 |

Visual and quantitative classifications at the initial visual read (blind to PET quantitation), the subsequent clinical read (leveraging robust PET-only processing and quantitation for all scans and confirmed via consensus conference for ambiguous scans), and the final C/Q determination (based on the clinical read and MRI-guided quantitation). MRI-based quantitation resolves 49% of C+Q- (43/88 cases) to C+Q+, and resolves 47% of C-Q+ (27/58 cases) to C-Q-. However, conversion rates from concordant to discordant classifications differ between C+Q+ and C-Q-. MRI-based quantitation converts 1% of C+Q+ (8/969) to C+Q-, and converts 5% of C-Q- (34/697 cases) to C-Q+. Abbreviations: C, clinical read binary status (positive or negative); MRI, magnetic resonance imaging; PET, positron emission tomography; Q, quantitative binary status (positive or negative).

**Table S2. Age at amyloid PET scan across C/Q groups**

| Cohort | Contrast | ΔEMM | 95% CI | FDR *P*-value |
|---|---|---|---|---|
| ADNI | (C-Q+) – (C-Q-) | 3.17 | (0.85, 5.48) | .022 |
| | (C+Q-) – (C-Q-) | 1.55 | (-0.93, 4.04) | .33 |
| | (C+Q-) – (C-Q+) | -1.61 | (-4.87, 1.65) | .33 |
| LEADS | (C-Q+) – (C-Q-) | 5.31 | (1.01, 9.62) | .048 |
| | (C+Q-) – (C-Q-) | 2.87 | (-2.81, 8.56) | .48 |
| | (C+Q-) – (C-Q+) | -2.44 | (-9.38, 4.50) | .49 |

Pairwise EMM differences ($EMM_{\text{Contrast 1}}$ - $EMM_{\text{Contrast 2}}$) in age between C-Q-, C+Q-, and C-Q+ groups. Two separate linear regression models were defined as age ~ C/Q status, assessed per cohort. The Benjamini-Hochberg procedure was used to adjust *p*-values for pairwise comparisons within each model. Abbreviations: ADNI, Alzheimer’s Disease Neuroimaging Initiative; C, clinical read binary status (positive or negative); ΔEMM, estimated marginal mean difference; LEADS, Longitudinal Early-onset Alzheimer’s Disease Study; Q, quantitative binary status (positive or negative).

**Table S3. Frequency of female sex, *APOE* ε4 carriage, cognitive impairment, comorbidities, amyloid tracer usage, and tau PET/biofluid data availability across C/Q groups**

| Outcome | Contrast | Odds ratio | 95% CI | FDR *P*-value |
|---|---|---|---|---|
| ADNI cohort | C-Q+ / C-Q- | 1.24 | (0.59, 2.57) | .57 |
| | C+Q- / C-Q- | 1.91 | (0.74, 4.89) | .54 |
| | C+Q- / C-Q+ | 1.54 | (0.48, 4.92) | .57 |
| Female sex | C-Q+ / C-Q- | 1.22 | (0.73, 2.05) | .45 |
| | C+Q- / C-Q- | 0.38 | (0.21, 0.70) | .0044 |
| | C+Q- / C-Q+ | 0.31 | (0.15, 0.67) | .0044 |
| *APOE* ε4 carriage | C-Q+ / C-Q- | 2.16 | (1.24, 3.75) | .015 |
| | C+Q- / C-Q- | 0.65 | (0.30, 1.41) | .27 |
| | C+Q- / C-Q+ | 0.30 | (0.12, 0.75) | .015 |
| Cardiovascular disease | C-Q+ / C-Q- | 1.51 | (0.75, 3.03) | .65 |
| | C+Q- / C-Q- | 1.34 | (0.64, 2.81) | .65 |
| | C+Q- / C-Q+ | 0.89 | (0.33, 2.38) | .81 |
| Tobacco use or substance use disorder history | C-Q+ / C-Q- | 1.81 | (0.99, 3.29) | .16 |
| | C+Q- / C-Q- | 1.29 | (0.63, 2.64) | .49 |
| | C+Q- / C-Q+ | 0.71 | (0.29, 1.73) | .49 |
| Cognitively impaired diagnosis | C-Q+ / C-Q- | 2.15 | (1.27, 3.66) | .014 |
| | C+Q- / C-Q- | 1.95 | (1.09, 3.46) | .035 |
| | C+Q- / C-Q+ | 0.90 | (0.43, 1.92) | .79 |
| CDR ≥ 1 | C-Q+ / C-Q- | 1.74 | (0.65, 4.64) | .40 |
| | C+Q- / C-Q- | 2.62 | (1.05, 6.59) | .12 |
| | C+Q- / C-Q+ | 1.51 | (0.43, 5.24) | .52 |
| Consensus required | C-Q+ / C-Q- | 6.55 | (3.84, 11.18) | $7.6 \times 10^{-12}$ |
| | C+Q- / C-Q- | 64.88 | (25.17, 167.23) | $1.7 \times 10^{-17}$ |
| | C+Q- / C-Q+ | 9.90 | (3.49, 28.05) | $1.6 \times 10^{-5}$ |
| Florbetaben tracer | C-Q+ / C-Q- | 0.77 | (0.46, 1.28) | .31 |
| | C+Q- / C-Q- | 0.52 | (0.29, 0.94) | .087 |
| | C+Q- / C-Q+ | 0.68 | (0.32, 1.44) | .31 |
| Tau PET available | C-Q+ / C-Q- | 1.33 | (0.74, 2.40) | .76 |
| | C+Q- / C-Q- | 1.10 | (0.59, 2.05) | .76 |
| | C+Q- / C-Q+ | 0.83 | (0.36, 1.88) | .76 |
| Lumipulse plasma in ADNI | C-Q+ / C-Q- | 0.86 | (0.49, 1.49) | .95 |
| | C+Q- / C-Q- | 0.88 | (0.48, 1.62) | .95 |
| | C+Q- / C-Q+ | 1.03 | (0.47, 2.26) | .95 |
| Mass spectrometry plasma in ADNI | C-Q+ / C-Q- | 0.63 | (0.38, 1.05) | .23 |
| | C+Q- / C-Q- | 0.67 | (0.39, 1.18) | .25 |
| | C+Q- / C-Q+ | 1.07 | (0.52, 2.21) | .85 |
| Elecsys CSF in ADNI | C-Q+ / C-Q- | 2.27 | (1.15, 4.47) | .026 |
| | C+Q- / C-Q- | 2.94 | (1.47, 5.87) | .0069 |
| | C+Q- / C-Q+ | 1.29 | (0.53, 3.17) | .58 |
| Simoa plasma in LEADS | C-Q+ / C-Q- | 0.99 | (0.47, 2.06) | .97 |
| | C+Q- / C-Q- | 0.64 | (0.25, 1.64) | .70 |
| | C+Q- / C-Q+ | 0.65 | (0.20, 2.07) | .70 |

Pairwise differences in the likelihood of each binary outcome expressed as odds ratios across C-Q-, C+Q-, and C-Q+ groups. Separate binary logistic regression models were defined as outcome ~ C/Q status. The Benjamini-Hochberg procedure was used to adjust *p*-values for pairwise comparisons within each model. Abbreviations: ADNI, Alzheimer’s Disease Neuroimaging Initiative; *APOE*, apolipoprotein E; C, clinical read binary status (positive or negative); CDR, Clinical Dementia Rating scale; CSF, cerebrospinal fluid; EMM, estimated marginal means; LEADS, Longitudinal Early-onset Alzheimer’s Disease Study; PET, positron emission tomography; Q, quantitative binary status (positive or negative).

**Table S4. MMSE comparison across C/Q groups**

| Contrast | ΔEMM | 95% CI | FDR *P*-value |
|---|---|---|---|
| (C-Q+) – (C-Q-) | -0.87 | (-1.61, -0.12) | .016 |
| (C+Q-) – (C-Q-) | -0.48 | (-1.30, 0.34) | .25 |
| (C+Q-) – (C-Q+) | 0.39 | (-0.68, 1.45) | .38 |

Pairwise EMM differences ($EMM_{\text{Contrast 1}}$ - $EMM_{\text{Contrast 2}}$) in MMSE. The Benjamini-Hochberg procedure was used to adjust *p*-values for pairwise comparisons within each model. Abbreviations: C, clinical read binary status (positive or negative); ΔEMM, estimated marginal mean difference; MMSE, Mini Mental State Examination; Q, quantitative binary status (positive or negative).

**Table S5. Neocortical amyloid burden comparisons across C/Q groups**

| Tracer(s) | Outcome | Contrast | ΔEMM | 95% CI | FDR *P*-value |
|---|---|---|---|---|---|
| Florbetaben and Florbetapir | Centiloids | (C-Q+) – (C-Q-) | 27.18 | (24.30, 30.06) | $5.7 \times 10^{-88}$ |
| | | (C+Q-) – (C-Q-) | 3.57 | (0.40, 6.74) | .0070 |
| | | (C+Q-) – (C-Q+) | -23.61 | (-27.72, -19.49) | $9.5 \times 10^{-39}$ |
| Florbetaben | MRI-guided SUVR | (C-Q+) – (C-Q-) | 0.14 | (0.13, 0.16) | $7.4 \times 10^{-44}$ |
| | | (C+Q-) – (C-Q-) | 0.03 | (0.01, 0.05) | .0022 |
| | | (C+Q-) – (C-Q+) | -0.11 | (-0.13, -0.08) | $5.2 \times 10^{-14}$ |
| Florbetapir | MRI-guided SUVR | (C-Q+) – (C-Q-) | 0.17 | (0.15, 0.19) | $4.5 \times 10^{-50}$ |
| | | (C+Q-) – (C-Q-) | 0.02 | (0.00, 0.04) | .025 |
| | | (C+Q-) – (C-Q+) | -0.15 | (-0.18, -0.12) | $3.3 \times 10^{-24}$ |

Pairwise EMM differences ($EMM_{\text{Contrast 1}}$ - $EMM_{\text{Contrast 2}}$) in centiloids or neocortical SUVRs. Three separate linear regression models were defined as centiloids ~ C/Q status or SUVR ~ C/Q status. SUVR models were evaluated separately by tracer. The Benjamini-Hochberg procedure was used to adjust *p*-values for pairwise comparisons within each model. Abbreviations: C, clinical read binary status (positive or negative); ΔEMM, estimated marginal mean difference; MRI, magnetic resonance imaging; Q, quantitative binary status (positive or negative); SUVR, standardized uptake value ratio.

**Table S6. Comparison of amyloid tracer binding in the non-centiloid cortical mask across C/Q groups**

| Tracer | Outcome | Contrast | ΔEMM | 95% CI | FDR *P*-value |
|---|---|---|---|---|---|
| Florbetaben | MRI-guided SUVR | (C-Q+) – (C-Q-) | 0.09 | (0.07, 0.11) | $4.1 \times 10^{-23}$ |
| | | (C+Q-) – (C-Q-) | 0.01 | (-0.01, 0.03) | .36 |
| | | (C+Q-) – (C-Q+) | -0.08 | (-0.10, -0.05) | $1.7 \times 10^{-9}$ |
| Florbetapir | MRI-guided SUVR | (C-Q+) – (C-Q-) | 0.10 | (0.08, 0.12) | $5.3 \times 10^{-20}$ |
| | | (C+Q-) – (C-Q-) | 0.01 | (-0.01, 0.03) | .22 |
| | | (C+Q-) – (C-Q+) | -0.09 | (-0.11, -0.06) | $2.4 \times 10^{-9}$ |

Pairwise EMM differences ($EMM_{\text{Contrast 1}}$ - $EMM_{\text{Contrast 2}}$) in cortical SUVRs outside the centiloid mask. Two linear regression models defined as SUVR ~ C/Q status were evaluated separately by tracer. The Benjamini-Hochberg procedure was used to adjust *p*-values for pairwise comparisons within each model. Abbreviations: C, clinical read binary status (positive or negative); ΔEMM, estimated marginal mean difference; MRI, magnetic resonance imaging; Q, quantitative binary status (positive or negative); SUVR, standardized uptake value ratio.

**Table S7. Comparison of amyloid tracer binding in the subcortical white matter, occipital cortex, and corpus callosum across C/Q groups**

| Tracer | Outcome | Contrast | ΔEMM | 95% CI | FDR *P*-value |
|---|---|---|---|---|---|
| Florbetaben | Eroded subcortical white matter SUVR | (C-Q+) – (C-Q-) | 0.15 | (0.10, 0.20) | $8.6 \times 10^{-8}$ |
| | | (C+Q-) – (C-Q-) | -0.10 | (-0.16, -0.03) | .0033 |
| | | (C+Q-) – (C-Q+) | -0.24 | (-0.33, -0.16) | $1.6 \times 10^{-8}$ |
| | Lateral occipital SUVR | (C-Q+) – (C-Q-) | 0.11 | (0.09, 0.14) | $9.9 \times 10^{-15}$ |
| | | (C+Q-) – (C-Q-) | 0.03 | (-0.01, 0.06) | .12 |
| | | (C+Q-) – (C-Q+) | -0.09 | (-0.13, -0.04) | $7.5 \times 10^{-5}$ |
| | Corpus callosum SUVR | (C-Q+) – (C-Q-) | 0.09 | (0.04, 0.14) | .0019 |
| | | (C+Q-) – (C-Q-) | -0.03 | (-0.10, 0.03) | .33 |
| | | (C+Q-) – (C-Q+) | -0.12 | (-0.21, -0.04) | .0041 |
| Florbetapir | Eroded subcortical white matter SUVR | (C-Q+) – (C-Q-) | 0.11 | (0.04, 0.18) | .0017 |
| | | (C+Q-) – (C-Q-) | -0.16 | (-0.24, -0.09) | $2.4 \times 10^{-5}$ |
| | | (C+Q-) – (C-Q+) | -0.28 | (-0.37, -0.18) | $9.2 \times 10^{-8}$ |
| | Lateral occipital SUVR | (C-Q+) – (C-Q-) | 0.10 | (0.07, 0.13) | $2.9 \times 10^{-10}$ |
| | | (C+Q-) – (C-Q-) | 0.08 | (0.05, 0.11) | $1.8 \times 10^{-6}$ |
| | | (C+Q-) – (C-Q+) | -0.02 | (-0.06, 0.02) | .31 |
| | Corpus callosum SUVR | (C-Q+) – (C-Q-) | 0.09 | (0.02, 0.16) | .011 |
| | | (C+Q-) – (C-Q-) | -0.10 | (-0.17, -0.02) | .011 |
| | | (C+Q-) – (C-Q+) | -0.19 | (-0.29, -0.09) | $3.8 \times 10^{-4}$ |

Pairwise EMM differences ($EMM_{\text{Contrast 1}}$ - $EMM_{\text{Contrast 2}}$) in white matter, occipital, and corpus callosum SUVRs. Six linear regression models defined as SUVR ~ C/Q status were evaluated separately by tracer. The Benjamini-Hochberg procedure was used to adjust *p*-values for pairwise comparisons within each model. Abbreviations: C, clinical read binary status (positive or negative); ΔEMM, estimated marginal mean difference; Q, quantitative binary status (positive or negative); SUVR, standardized uptake value ratio.

**Table S8. Neocortical amyloid burden renormalized by subcortical white matter and composite reference: comparisons across C/Q groups**

| Outcome | Reference ROI | Tracer | Contrast | ΔEMM | 95% CI | FDR *P*-value |
|---|---|---|---|---|---|---|
| Neocortical SUVR | Subcortical white matter | Florbetaben | (C-Q+) – (C-Q-) | 0.03 | (0.02, 0.05) | $4.6 \times 10^{-6}$ |
| | | | (C+Q-) – (C-Q-) | 0.05 | (0.03, 0.06) | $5.0 \times 10^{-8}$ |
| | | | (C+Q-) – (C-Q+) | 0.02 | (0.00, 0.04) | .13 |
| | | Florbetapir | (C-Q+) – (C-Q-) | 0.06 | (0.04, 0.08) | $7.3 \times 10^{-13}$ |
| | | | (C+Q-) – (C-Q-) | 0.06 | (0.05, 0.08) | $7.3 \times 10^{-13}$ |
| | | | (C+Q-) – (C-Q+) | 0.00 | (-0.02, 0.03) | .75 |
| | Composite: subcortical white matter, brainstem, whole cerebellum | Florbetaben | (C-Q+) – (C-Q-) | 0.07 | (0.05, 0.08) | $2.1 \times 10^{-22}$ |
| | | | (C+Q-) – (C-Q-) | 0.04 | (0.03, 0.06) | $5.5 \times 10^{-7}$ |
| | | | (C+Q-) – (C-Q+) | -0.03 | (-0.05, -0.01) | .0076 |
| | | Florbetapir | (C-Q+) – (C-Q-) | 0.09 | (0.08, 0.11) | $3.1 \times 10^{-32}$ |
| | | | (C+Q-) – (C-Q-) | 0.05 | (0.04, 0.07) | $5.9 \times 10^{-12}$ |
| | | | (C+Q-) – (C-Q+) | -0.04 | (-0.06, -0.02) | $8.0 \text{ x } 10^{-5}$ |

Pairwise EMM differences ($EMM_{\text{Contrast 1}}$ - $EMM_{\text{Contrast 2}}$) in neocortical SUVRs divided by a subcortical white matter or composite reference region. Four linear regression models defined as SUVR ~ C/Q status were evaluated separately by tracer. The Benjamini-Hochberg procedure was used to adjust *p*-values for pairwise comparisons within each model. Abbreviations: C, clinical read binary status (positive or negative); ΔEMM, estimated marginal mean difference; Q, quantitative binary status (positive or negative); ROI, region of interest; SUVR, standardized uptake value ratio.

**Table S9. Volume comparison of centiloid mask, total intracranial volume, subcortical white matter, occipital cortex, and corpus callosum across C/Q groups**

| Outcome | Contrast | ΔEMM | 95% CI | FDR *P*-value |
| --- | --- | --- | --- | --- |
| Global neocortex | (C-Q+) – (C-Q-) | -4.32 | (-10.54, 1.91) | .14 |
| | (C+Q-) – (C-Q-) | 2.49 | (-4.52, 9.50) | .39 |
| | (C+Q-) – (C-Q+) | 6.81 | (-2.21, 15.83) | .14 |
| TIV | (C-Q+) – (C-Q-) | -20.65 | (-72.89, 31.58) | .34 |
| | (C+Q-) – (C-Q-) | 59.10 | (0.44, 117.76) | .024 |
| | (C+Q-) – (C-Q+) | 79.76 | (4.29, 155.22) | .024 |
| Subcortical white matter | (C-Q+) – (C-Q-) | -10.76 | (-17.95, -3.57) | .0051 |
| | (C+Q-) – (C-Q-) | 10.95 | (2.85, 19.05) | .0081 |
| | (C+Q-) – (C-Q+) | 21.71 | (11.30, 32.13) | $1.4 \times 10^{-4}$ |
| Lateral occipital | (C-Q+) – (C-Q-) | -0.10 | (-0.75, 0.55) | .76 |
| | (C+Q-) – (C-Q-) | 0.12 | (-0.61, 0.86) | .76 |
| | (C+Q-) – (C-Q+) | 0.23 | (-0.72, 1.17) | .76 |
| Corpus callosum | (C-Q+) – (C-Q-) | -0.03 | (-0.16, 0.10) | .66 |
| | (C+Q-) – (C-Q-) | 0.03 | (-0.12, 0.18) | .66 |
| | (C+Q-) – (C-Q+) | 0.06 | (-0.13, 0.26) | .66 |

Pairwise EMM differences ($EMM_{\text{Contrast 1}}$ - $EMM_{\text{Contrast 2}}$) in global and regional volumes. Five linear regression models were defined as volume ~ C/Q status + TIV. The Benjamini-Hochberg procedure was used to adjust *p*-values for pairwise comparisons within each model. Abbreviations: C, clinical read binary status (positive or negative); ΔEMM, estimated marginal mean difference; Q, quantitative binary status (positive or negative); SUVR, standardized uptake value ratio; TIV, total intracranial volume; WM, white matter.

**Table S10. Tau burden comparisons in entorhinal cortex and temporal metaROI across C/Q groups**

| Outcome | Contrast | ΔEMM | 95% CI | FDR *P*-value |
| --- | --- | --- | --- | --- |
| Entorhinal SUVR | (C-Q+) – (C-Q-) | -0.12 | (-0.19, -0.06) | $7.6 \text{ x } 10^{-4}$ |
| | (C+Q-) – (C-Q-) | -0.09 | (-0.16, -0.01) | .031 |
| | (C+Q-) – (C-Q+) | 0.04 | (-0.06, 0.13) | .55 |
| Temporal metaROI SUVR | (C-Q+) – (C-Q-) | -0.09 | (-0.13, -0.05) | $4.7 \times 10^{-4}$ |
| | (C+Q-) – (C-Q-) | -0.08 | (-0.13, -0.03) | .0050 |
| | (C+Q-) – (C-Q+) | 0.01 | (-0.05, 0.08) | .70 |

Pairwise EMM differences ($EMM_{\text{Contrast 1}}$ - $EMM_{\text{Contrast 2}}$) in regional tau PET SUVRs. Two linear regression models were defined as SUVR ~ C/Q status. The Benjamini-Hochberg procedure was used to adjust *p*-values for pairwise comparisons within each model. Abbreviations: C, clinical read binary status (positive or negative); ΔEMM, estimated marginal mean difference; Q, quantitative binary status (positive or negative); ROI, region of interest; SUVR, standardized uptake value ratio.

**Table S11. Fluid biomarker comparisons across C/Q groups**

| Cohort | Biofluid | Assay/Platform | Outcome | Contrast | EMM ratio | 95% CI | FDR *P*-value |
|---|---|---|---|---|---|---|---|
| ADNI | Plasma | Fujirebio Lumipulse G1200 | Aβ42/40 | C-Q+ / C-Q- | 0.90 | (0.85, 0.95) | $3.9 \times 10^{-4}$ |
| | | | | C+Q- / C-Q- | 0.95 | (0.89, 1.01) | .11 |
| | | | | C+Q- / C-Q+ | 1.06 | (0.97, 1.14) | .19 |
| | | | ptau217/Aβ42 | C-Q+ / C-Q- | 1.79 | (1.51, 2.12) | $1.5 \times 10^{-10}$ |
| | | | | C+Q- / C-Q- | 1.20 | (0.99, 1.45) | .060 |
| | | | | C+Q- / C-Q+ | 0.67 | (0.52, 0.86) | .0021 |
| | | | NfL | C-Q+ / C-Q- | 1.15 | (0.97, 1.36) | .15 |
| | | | | C+Q- / C-Q- | 0.90 | (0.76, 1.11) | .37 |
| | | | | C+Q- / C-Q+ | 0.80 | (0.62, 1.02) | .15 |
| | | | GFAP | C-Q+ / C-Q- | 1.23 | (1.04, 1.45) | .042 |
| | | | | C+Q- / C-Q- | 1.07 | (0.89, 1.30) | .46 |
| | | | | C+Q- / C-Q+ | 0.87 | (0.68, 1.11) | .40 |
| | | C2N Precivity AD2/LC-MS | Aβ42/40 | C-Q+ / C-Q- | 0.94 | (0.90, 0.98) | .015 |
| | | | | C+Q- / C-Q- | 0.97 | (0.92, 1.01) | .21 |
| | | | | C+Q- / C-Q+ | 1.03 | (0.97, 1.09) | .40 |
| | | | APS2 | C-Q+ / C-Q- | 2.16 | (1.69, 2.76) | $3.6 \times 10^{-9}$ |
| | | | | C+Q- / C-Q- | 1.87 | (1.44, 2.44) | $5.8 \times 10^{-6}$ |
| | | | | C+Q- / C-Q+ | 0.87 | (0.61, 1.23) | .42 |
| | | | ptau217/np217 | C-Q+ / C-Q- | 1.79 | (1.53, 2.09) | $3.3 \times 10^{-12}$ |
| | | | | C+Q- / C-Q- | 1.65 | (1.39, 1.96) | $1.6 \times 10^{-8}$ |
| | | | | C+Q- / C-Q+ | 0.92 | (0.74, 1.15) | .48 |
| | CSF | Roche Elecsys | ptau181/Aβ42 | C-Q+ / C-Q- | 1.81 | (1.33, 2.47) | $7.7 \times 10^{-4}$ |
| | | | | C+Q- / C-Q- | 1.31 | (0.96, 1.78) | .11 |
| | | | | C+Q- / C-Q+ | 0.72 | (0.48, 1.08) | .11 |
| | | | tTau/Aβ42 | C-Q+ / C-Q- | 1.80 | (1.35, 2.39) | $3.4 \times 10^{-4}$ |
| | | | | C+Q- / C-Q- | 1.32 | (0.99, 1.76) | .083 |
| | | | | C+Q- / C-Q+ | 0.74 | (0.51, 1.07) | .11 |
| LEADS | Plasma | ALZpath/ Quanterix Simoa HD-X | ptau217 | C-Q+ / C-Q- | 1.83 | (1.08, 3.11) | .020 |
| | | | | C+Q- / C-Q- | 1.98 | (0.99, 3.98) | .029 |
| | | | | C+Q- / C-Q+ | 1.08 | (0.46, 2.54) | .82 |

Pairwise EMM ratios ($EMM_{\text{Contrast 1}}$ / $EMM_{\text{Contrast 2}}$) in plasma and CSF biomarker outcomes. Ten linear regression models defined as outcome ~ C/Q status were evaluated separately by biomarker. The Benjamini-Hochberg procedure was used to adjust *p*-values for pairwise comparisons within each model. Abbreviations: Aβ, amyloid-beta; ADNI, Alzheimer’s Disease Neuroimaging Initiative; APS2, Amyloid Probability Score 2; C, clinical read binary status (positive or negative); EMM, estimated marginal mean; GFAP, glial fibrillary acidic protein; LC-MS, liquid chromatography-mass spectrometry; LEADS, Longitudinal Early-onset Alzheimer’s Disease Study; NfL, neurofilament light chain; ptau, phosphorylated tau; tTau, total tau; Q, quantitative binary status (positive or negative).

**Table S12. Longitudinal amyloid trajectories across C/Q groups**

| Outcome | Predictor | $\beta$ | 95% CI | *P*-value |
|---|---|---|---|---|
| Centiloids | Time from C/Q scan | 0.25 | (0.04, 0.46) | 0.021 |
| | C/Q status | | | |
| | C-Q- | — | — | |
| | C-Q+ | 31 | (21, 41) | $6.8 \times 10^{-10}$ |
| | C+Q- | 3.8 | (-7.1, 15) | 0.5 |
| | C+Q+ | 89 | (86, 93) | $<2 \times 10^{-16}$ |
| | Time from C/Q scan * C/Q status | | | |
| | Time from C/Q scan * C-Q+ | 1.7 | (1.1, 2.2) | $5.1 \times 10^{-10}$ |
| | Time from C/Q scan * C+Q- | 1.4 | (0.64, 2.2) | .00035 |
| | Time from C/Q scan * C+Q+ | 4.2 | (3.9, 4.5) | $<2 \times 10^{-16}$ |
| Florbetaben $SUVR_{\text{global neocort/subcort WM}}$ | Time from C/Q scan | $2.99 \times 10^{-4}$ | ($-6.1 \times 10^{-4}$, 0.001) | 0.5 |
| | C/Q status | | | |
| | C-Q- | — | — | |
| | C-Q+ | 0.06 | (0.01, 0.12) | 0.020 |
| | C+Q- | 0.06 | (-0.006, 0.13) | 0.076 |
| | C+Q+ | 0.32 | (0.30, 0.33) | $<2 \times 10^{-16}$ |
| | Time from C/Q scan * C/Q status | | | |
| | Time from C/Q scan * C-Q+ | 0.013 | (0.009, 0.02) | $1.09 \times 10^{-9}$ |
| | Time from C/Q scan * C+Q- | 0.009 | (0.0004, 0.01) | $2.71 \times 10^{-4}$ |
| | Time from C/Q scan * C+Q+ | 0.012 | (0.011, 0.013) | $<2 \times 10^{-16}$ |
| Florbetapir $SUVR_{\text{global neocort/subcort WM}}$ | Time from C/Q scan | $-4.81 \times 10^{-4}$ | (-0.001, .0001) | 0.12 |
| | C/Q status | | | |
| | C-Q- | — | — | |
| | C-Q+ | 0.06 | (0.03, 0.10) | $5.3 \times 10^{-4}$ |
| | C+Q- | 0.07 | (0.03, 0.11) | $1.8 \times 10^{-4}$ |
| | C+Q+ | 0.22 | (0.21, 0.24) | $<2 \times 10^{-16}$ |
| | Time from C/Q scan * C/Q status | | | |
| | Time from C/Q scan * C-Q+ | .005 | (0.003, 0.006) | $2.8 \times 10^{-9}$ |
| | Time from C/Q scan * C+Q- | .007 | (0.005, 0.0096) | $5.1 \times 10^{-11}$ |
| | Time from C/Q scan * C+Q+ | .012 | (0.011, 0.013) | $<2 \times 10^{-16}$ |

Linear mixed effects model outcomes comparing amyloid PET slopes over time across C/Q groups. Three models were defined as outcome ~ time from C/Q scan + C/Q status + (time from C/Q scan * C/Q status). Neocortical SUVR outcomes were divided by the eroded white matter reference region, and SUVR models were evaluated separately by tracer. Abbreviations: $\beta$, model-derived slope; C, clinical read binary status (positive or negative); global neocort, global neocortex; Q, quantitative binary status (positive or negative); subcort WM, subcortical white matter; SUVR, standardized uptake value ratio.

**Table S13. Postmortem neuropathology severity**

| Characteristic | Participant 1 | Participant 2 | Participant 3 | C-Q- (N=3) | C+Q+ (N=61) |
|---|---|---|---|---|---|
| C/Q status | C-Q+ | C+Q- | C+Q- | C-Q- | C+Q+ |
| Amyloid PET tracer | | | | | |
| Florbetaben | - | 1 | - | 3 | 38 |
| Florbetapir | 1 | - | 1 | - | 23 |
| Amyloid PET signal, CL | 22 | 2 | 0 | 3 (8.5) | 107 (32.3) |
| Cohort | | | | | |
| ADNI | 1 | - | 1 | 1 | 26 |
| LEADS | - | 1 | - | 2 | 35 |
| Age at C/Q scan, years* | 75-80 | 60-65 | 75-80 | 67.8 (18.5) | 68.3 (10.9) |
| Cognitive status at C/Q scan** | | | | | |
| MCI | - | - | 1 | - | 13 |
| Dementia | 1 | 1 | - | 3 | 47 |
| Sex | | | | | |
| Female | - | - | - | 1 | 26 |
| Male | 1 | 1 | 1 | 2 | 35 |
| *APOE* genotype | | | | | |
| ε2/ε3 | - | - | 1 | - | 4 |
| ε2/ε4 | - | - | - | - | 1 |
| ε3/ε3 | 1 | 1 | - | 2 | 17 |
| ε3/ε4 | - | - | - | 1 | 29 |
| ε4/ε4 | - | - | - | - | 10 |
| Ethnoracial group | | | | | |
| Black | - | - | - | - | 1 |
| White | 1 | 1 | 1 | 3 | 60 |
| Time from C/Q scan to autopsy, years | 1.1 | 1.4 | 0.9 | 2.4 (1.9) | 3.9 (1.8) |
| ADNC rating | | | | | |
| 0 (none) | - | - | 1 | 1 | - |
| 1 (low) | - | - | - | - | 1 |
| 2 (moderate) | - | - | - | 1 | 3 |
| 3 (high) | 1 | 1 | - | 1 | 57 |
| Thal stage | | | | | |
| A0 | - | - | 1 | 1 | - |
| A1 | - | - | - | - | - |
| A2 | - | - | - | 1 | 1 |
| A3 | 1 | 1 | - | 1 | 60 |
| Braak stage | | | | | |
| B0 | - | - | - | 1 | - |
| B1 | - | - | 1 | - | 1 |
| B2 | - | - | - | 1 | 4 |
| B3 | 1 | 1 | - | 1 | 56 |
| CERAD neuritic plaques | | | | | |
| C0 | - | - | 1 | 1 | 1 |
| C1 | - | - | - | 1 | 2 |
| C2 | - | - | - | - | 10 |
| C3 | 1 | 1 | - | 1 | 48 |
| Cerebral amyloid angiopathy | | | | | |
| 0 (none) | 1 | - | 1 | 2 | 53 |
| 1 (low) | - | - | - | 1 | 4 |
| 2 (moderate) | - | - | - | - | 1 |
| 3 (frequent) | - | 1 | - | - | 3 |

*Ages for individual participants are presented in 5-year bins to protect the personal health information of the participants **Missing data for cognitive status (n=1 C+Q+)

Demographic, clinical, and pathologic summaries of the three discordant cases and concordant cases with autopsy data. For C+Q+, continuous variables are summarized as a mean and standard deviation, and categorical variables are presented as sample counts. Abbreviations: ADNC, Alzheimer’s Disease neuropathologic changes; ADNI, Alzheimer’s Disease Neuroimaging Initiative; *APOE*, apolipoprotein E; C, clinical read binary status (positive or negative); CERAD, Consortium to Establish a Registry for Alzheimer’s Disease; CL, centiloids; LEADS, Longitudinal Early-onset Alzheimer’s Disease Study; MCI, mild cognitive impairment; PET, positron emission tomography; Q, quantitative binary status (positive or negative).

**Table S14. Sex interactions with total intracranial volume and amyloid SUVR of neocortex, subcortical white matter, occipital cortex, corpus callosum across C/Q groups**

| Outcome | Tracer | Sex | Contrast | ΔEMM | 95% CI | FDR *P*-value |
| --- | --- | --- | --- | --- | --- | --- |
| Neocortical SUVR | Florbetaben | Female | (C-Q+) – (C-Q-) | 0.14 | (0.12, 0.16) | $3.0 \times 10^{-29}$ |
| | | | (C+Q-) – (C-Q-) | 0.01 | (-0.04, 0.06) | .78 |
| | | | (C+Q-) – (C-Q+) | -0.13 | (-0.19, -0.08) | $4.1 \times 10^{-6}$ |
| | | Male | (C-Q+) – (C-Q-) | 0.14 | (0.11, 0.17) | $1.5 \times 10^{-20}$ |
| | | | (C+Q-) – (C-Q-) | 0.05 | (0.02, 0.07) | $2.2 \times 10^{-4}$ |
| | | | (C+Q-) – (C-Q+) | -0.09 | (-0.13, -0.06) | $4.9 \times 10^{-7}$ |
| | Florbetapir | Female | (C-Q+) – (C-Q-) | 0.16 | (0.14, 0.19) | $6.0 \times 10^{-30}$ |
| | | | (C+Q-) – (C-Q-) | 0.02 | (-0.01, 0.05) | .19 |
| | | | (C+Q-) – (C-Q+) | -0.14 | (-0.18, -0.10) | $2.4 \times 10^{-12}$ |
| | | Male | (C-Q+) – (C-Q-) | 0.19 | (0.16, 0.22) | $6.0 \times 10^{-30}$ |
| | | | (C+Q-) – (C-Q-) | 0.03 | (0.00, 0.06) | .03 |
| | | | (C+Q-) – (C-Q+) | -0.16 | (-0.20, -0.12) | $7.8 \times 10^{-15}$ |
| TIV | – | Female | (C-Q+) – (C-Q-) | -16.06 | (-61.66, 29.54) | .83 |
| | | | (C+Q-) – (C-Q-) | 35.39 | (-32.11, 102.90) | .83 |
| | | | (C+Q-) – (C-Q+) | 51.45 | (-27.63, 130.53) | .83 |
| | | Male | (C-Q+) – (C-Q-) | -10.64 | (-64.70, 43.42) | .83 |
| | | | (C+Q-) – (C-Q-) | 5.39 | (-43.12, 53.89) | .83 |
| | | | (C+Q-) – (C-Q+) | 16.02 | (-53.28, 85.33) | .83 |
| Subcortical white matter SUVR | Florbetaben | Female | (C-Q+) – (C-Q-) | 0.14 | (0.07, 0.20) | $2.9 \times 10^{-4}$ |
| | | | (C+Q-) – (C-Q-) | -0.10 | (-0.26, 0.05) | .19 |
| | | | (C+Q-) – (C-Q+) | -0.24 | (-0.41, -0.07) | .0077 |
| | | Male | (C-Q+) – (C-Q-) | 0.16 | (0.08, 0.24) | $3.7 \times 10^{-4}$ |
| | | | (C+Q-) – (C-Q-) | -0.08 | (-0.15, -0.01) | .032 |
| | | | (C+Q-) – (C-Q+) | -0.24 | (-0.35, -0.13) | $6.0 \times 10^{-5}$ |
| | Florbetapir | Female | (C-Q+) – (C-Q-) | 0.09 | (0.00, 0.18) | .058 |
| | | | (C+Q-) – (C-Q-) | -0.17 | (-0.29, -0.06) | .0039 |
| | | | (C+Q-) – (C-Q+) | -0.26 | (-0.40, -0.13) | $5.0 \times 10^{-4}$ |
| | | Male | (C-Q+) – (C-Q-) | 0.14 | (0.04, 0.25) | .011 |
| | | | (C+Q-) – (C-Q-) | -0.14 | (-0.24, -0.04) | .0079 |
| | | | (C+Q-) – (C-Q+) | -0.29 | (-0.42, -0.15) | $3.5 \times 10^{-4}$ |
| Lateral occipital SUVR | Florbetaben | Female | (C-Q+) – (C-Q-) | 0.10 | (0.06, 0.13) | $2.4 \times 10^{-7}$ |
| | | | (C+Q-) – (C-Q-) | 0.03 | (-0.05, 0.11) | .45 |
| | | | (C+Q-) – (C-Q+) | -0.07 | (-0.15, 0.02) | .16 |
| | | Male | (C-Q+) – (C-Q-) | 0.13 | (0.09, 0.18) | $1.0 \times 10^{-8}$ |
| | | | (C+Q-) – (C-Q-) | 0.03 | (0.00, 0.07) | .11 |
| | | | (C+Q-) – (C-Q+) | -0.10 | (-0.15, -0.05) | $6.5 \times 10^{-4}$ |
| | Florbetapir | Female | (C-Q+) – (C-Q-) | 0.10 | (0.07, 0.14) | $1.4 \times 10^{-6}$ |
| | | | (C+Q-) – (C-Q-) | 0.08 | (0.03, 0.13) | .0019 |
| | | | (C+Q-) – (C-Q+) | -0.03 | (-0.08, 0.03) | .47 |
| | | Male | (C-Q+) – (C-Q-) | 0.10 | (0.05, 0.15) | $7.7 \times 10^{-5}$ |
| | | | (C+Q-) – (C-Q-) | 0.09 | (0.05, 0.14) | $7.7 \times 10^{-5}$ |
| | | | (C+Q-) – (C-Q+) | -0.01 | (-0.07, 0.05) | .83 |
| Corpus callosum SUVR | Florbetaben | Female | (C-Q+) – (C-Q-) | 0.05 | (-0.02, 0.11) | .24 |
| | | | (C+Q-) – (C-Q-) | -0.10 | (-0.25, 0.05) | .25 |
| | | | (C+Q-) – (C-Q+) | -0.14 | (-0.30, 0.02) | .17 |
| | | Male | (C-Q+) – (C-Q-) | 0.14 | (0.06, 0.22) | .003 |
| | | | (C+Q-) – (C-Q-) | 0.02 | (-0.05, 0.09) | .64 |
| | | | (C+Q-) – (C-Q+) | -0.13 | (-0.23, -0.02) | .046 |
| | Florbetapir | Female | (C-Q+) – (C-Q-) | 0.08 | (-0.01, 0.17) | .091 |
| | | | (C+Q-) – (C-Q-) | -0.10 | (-0.21, 0.01) | .091 |
| | | | (C+Q-) – (C-Q+) | -0.18 | (-0.31, -0.05) | .036 |
| | | Male | (C-Q+) – (C-Q-) | 0.10 | (0.00, 0.21) | .091 |
| | | | (C+Q-) – (C-Q-) | -0.07 | (-0.17, 0.03) | .17 |
| | | | (C+Q-) – (C-Q+) | -0.17 | (-0.31, -0.04) | .036 |

Pairwise EMM differences ($EMM_{\text{Contrast 1}}$ - $EMM_{\text{Contrast 2}}$) in regional SUVRs and total intracranial volume across C/Q status and sex. Five linear regression models were defined as outcome ~ C/Q status × sex; SUVR models were evaluated separately by biomarker. The Benjamini-Hochberg procedure was used to adjust *p*-values for pairwise comparisons within each model. Abbreviations: C, clinical read binary status (positive or negative); ΔEMM, estimated marginal mean difference; Q, quantitative binary status (positive or negative); TIV, total intracranial volume; SUVR, standardized uptake value ratio.

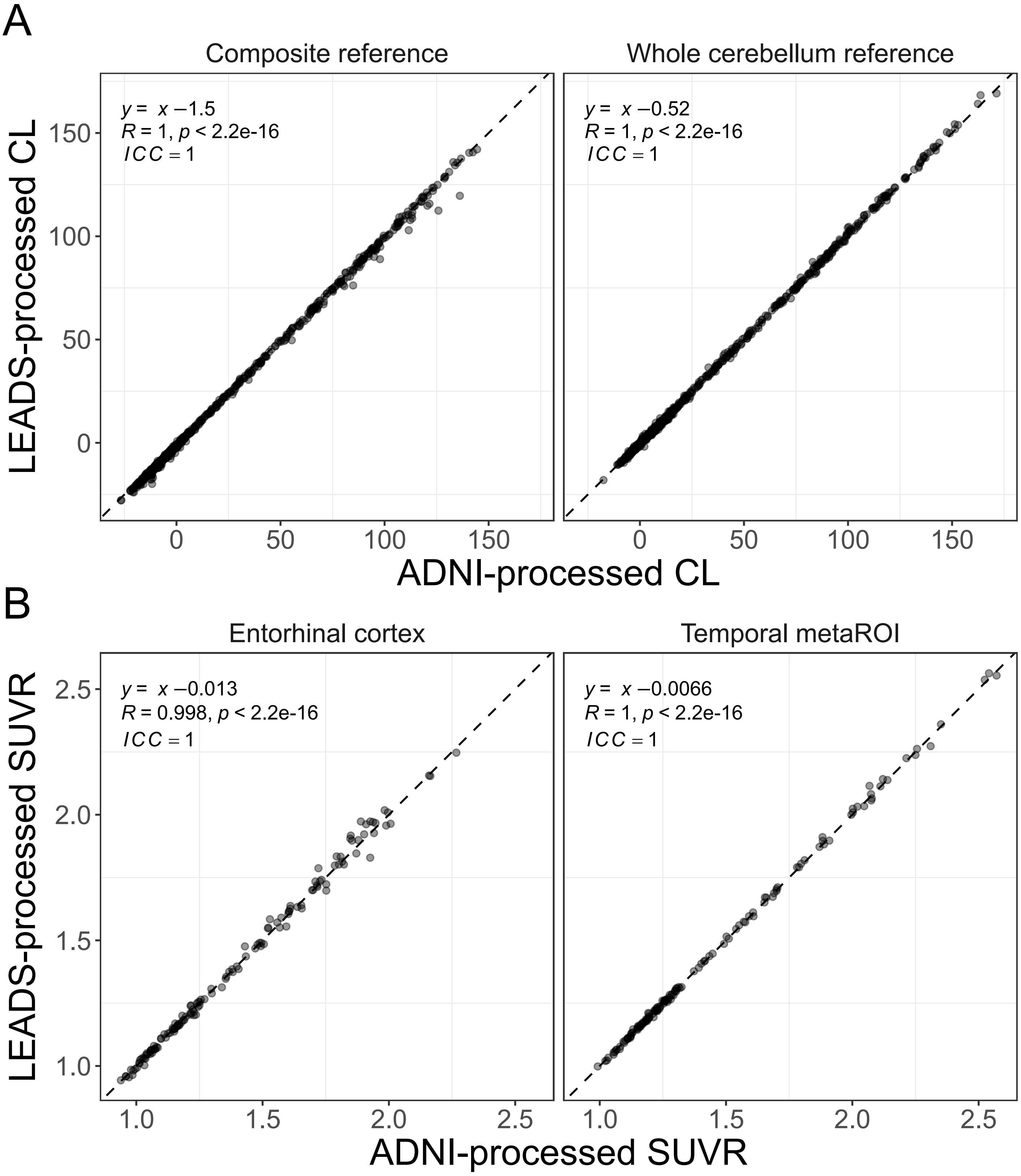



**Figure S1. Harmonizability of ADNI and LEADS PET processing methods.**

Amyloid and tau PET quantitation is comparable between ADNI and LEADS. (**A**) Comparison of centiloids generated via LEADS vs. ADNI processing, showing near-perfect correlation for CLs normalized by both whole cerebellum (left) and white matter-containing reference region (right). (**B**) Comparison of tau SUVRs generated via LEADS vs. ADNI processing, showing near-perfect correlation for both entorhinal (left) and temporal metaROI (right) SUVRs. Abbreviations: ADNI, Alzheimer’s Disease Neuroimaging Initiative; CL, centiloids; ICC, intraclass correlation; LEADS, Longitudinal Early-onset Alzheimer’s Disease Study; PET, positron emission tomography; ROI, region of interest; SUVR, standardized uptake value ratio.

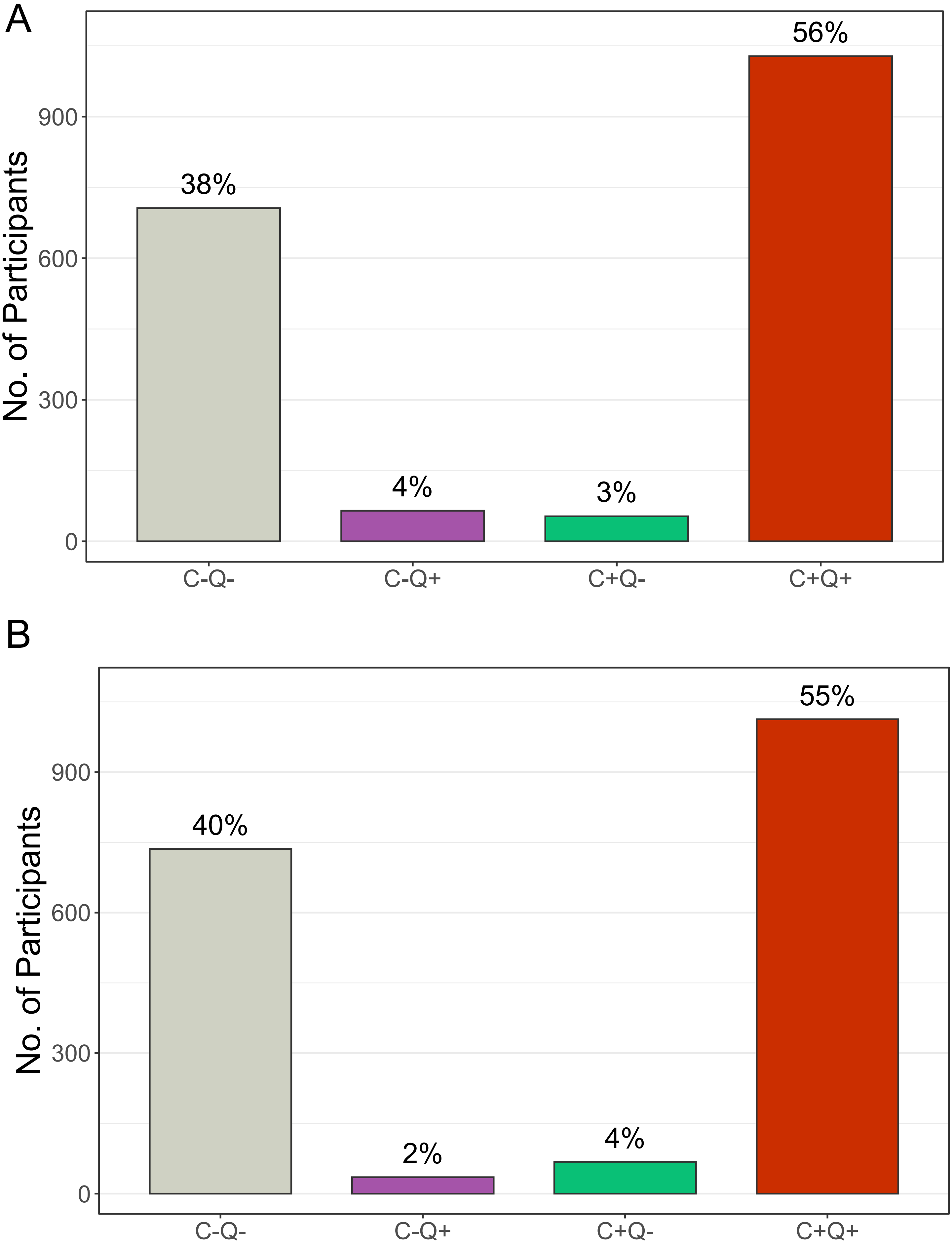


**Figure S2. Distribution of C/Q classifications across different positivity thresholds.**

Distribution of C/Q classifications across the ADNI and LEADS combined cohort based on (**A**) the 18 CL threshold defined in Blazhenets et al. 2026 and (**B**) the 24 CL threshold defined in Zeltzer et al. 2025. Abbreviations: ADNI, Alzheimer’s Disease Neuroimaging Initiative; AUC: area under the curve; C, clinical read binary status (positive or negative); CL, centiloids; LEADS, Longitudinal Early-onset Alzheimer’s Disease Study; Q, quantitative binary status (positive or negative).

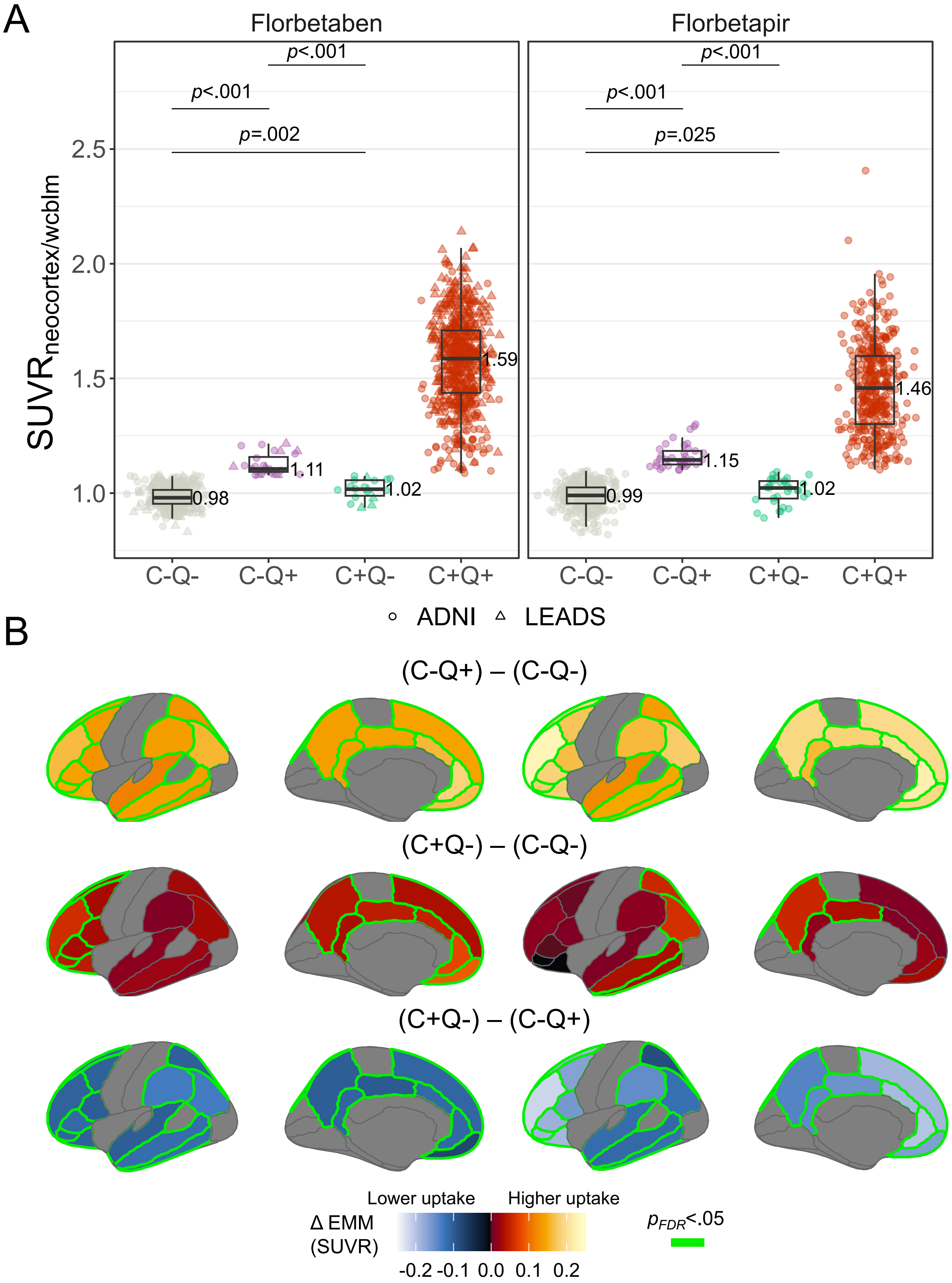


**Figure S3. Amyloid tracer uptake in the global neocortex.**

(**A**) Scatter plots depict distributions of florbetaben (left) and florbetapir (right) cortical PET signal across the C/Q groups. SUVRs are displayed separately by amyloid tracer, due to their distinct uptake and decay profiles. Concordant negative (C-Q-) scans are shown in gray, and concordant positive (C+Q+) scans are in red. Discordant scans are in purple (C-Q+) and green (C+Q-). ADNI and LEADS participants are depicted with circles and triangles, respectively. Median SUVRs are displayed to the right of each group’s distribution. Significance of SUVR ΔEMM across C-Q- and the discordant groups is denoted by *p*-values. (**B**) Regional SUVR ΔEMM shown between C-Q- and the discordant groups for florbetaben (left) and florbetapir (right). ΔEMM are expressed as the difference between group 1 and 2 (i.e., 1 - 2). Warmer colors indicate that the regional SUVR is larger in group 1 than in group 2, and cooler colors indicate that the regional SUVR is smaller in group 1 than in group 2. Regions with significant group differences in tracer uptake ($p<.05$ Benjamini-Hochberg adjusted across 60 tests=20 regions x 3 pairwise tests per model) are outlined in green. Abbreviations: ADNI, Alzheimer’s Disease Neuroimaging Initiative; C, clinical read binary status (positive or negative); ΔEMM, estimated marginal mean difference; LEADS, Longitudinal Early-onset Alzheimer’s Disease Study; Q, quantitative binary status (positive or negative); SUVR, standardized uptake value ratio; wcblm; whole cerebellum.

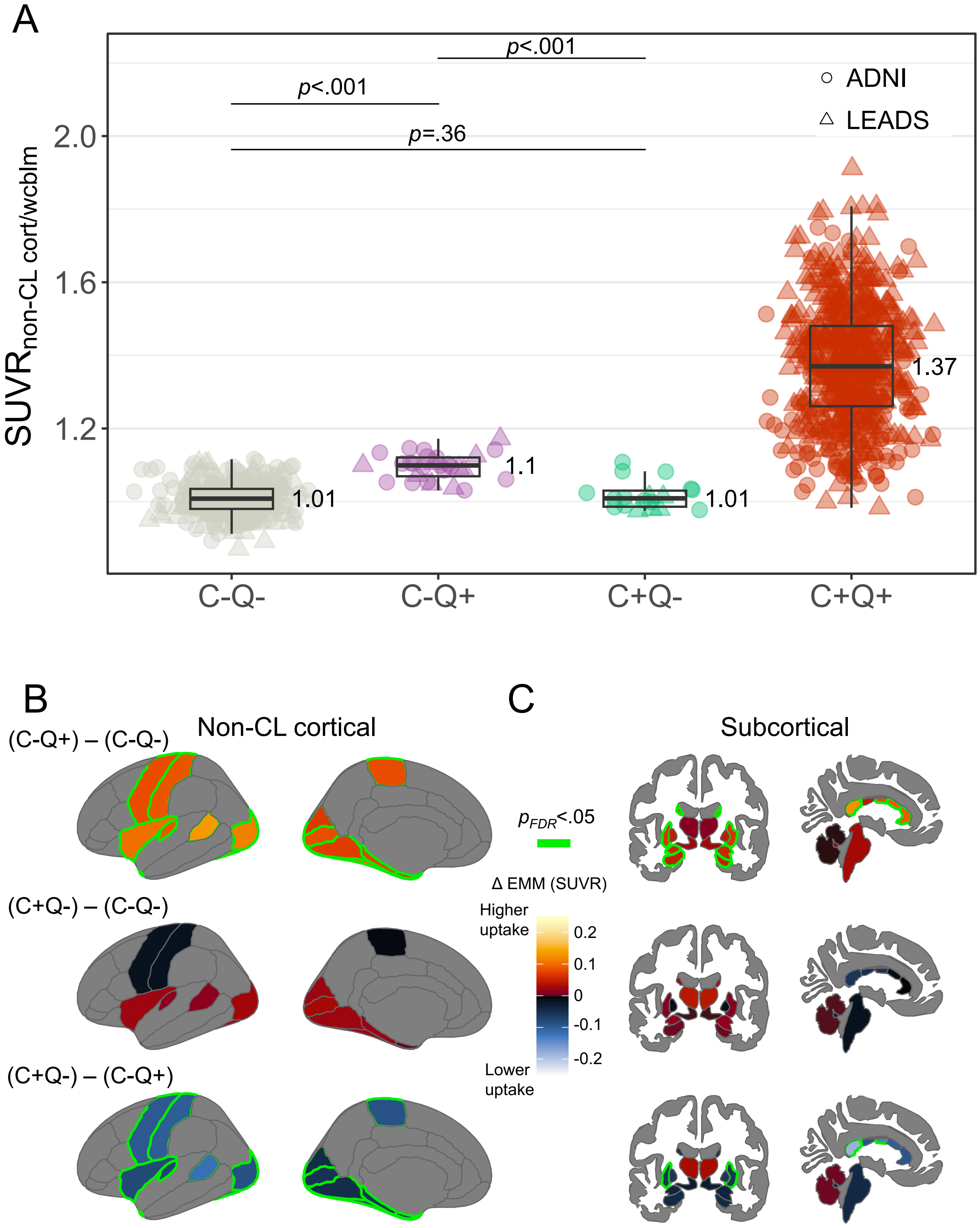


**Figure S4. Florbetaben uptake in the non-centiloid neocortex and subcortical regions.**

(**A**) Scatter plots depict the distribution of florbetaben SUVRs for the mask comprising all cortical regions outside of the centiloid mask across C/Q groups. Concordant negative (C-Q-) scans are shown in gray, and concordant positive (C+Q+) scans are in red. Discordant scans are in purple (C-Q+) and green (C+Q-). ADNI and LEADS participants are depicted with circles and triangles, respectively. Median SUVRs are displayed to the right of each group’s distribution. Significance of SUVR ΔEMM across C-Q- and the discordant groups is denoted by *p*-values. Cortical maps show SUVR ΔEMM across C/Q groups. ΔEMM are calculated for (**B**) bilateral cortical regions outside the centiloid mask and (**C**) subcortical regions. Subcortical regions include the amygdala, brainstem, caudate nucleus, corpus callosum subdivisions, cerebellar cortex and white matter, hippocampus, pallidum, putamen, thalamus proper, and ventral diencephalon. ΔEMM are expressed as the difference between group 1 and 2 (i.e., 1 - 2). Warmer colors indicate that the regional SUVR is larger in group 1 than in group 2, and cooler colors indicate that the regional SUVR is smaller in group 1 than in group 2. Regions with significant group differences in tracer uptake ($p<.05$ Benjamini-Hochberg adjusted across 90 tests=30 regions x 3 pairwise tests per model) are outlined in green. Abbreviations: ADNI, Alzheimer’s Disease Neuroimaging Initiative; C, clinical read binary status (positive or negative); ΔEMM, estimated marginal mean difference; LEADS, Longitudinal Early-onset Alzheimer’s Disease Study; non-CL cort, cortical regions outside the centiloid mask; Q, quantitative binary status (positive or negative); SUVR, standardized uptake value ratio; wcblm; whole cerebellum.

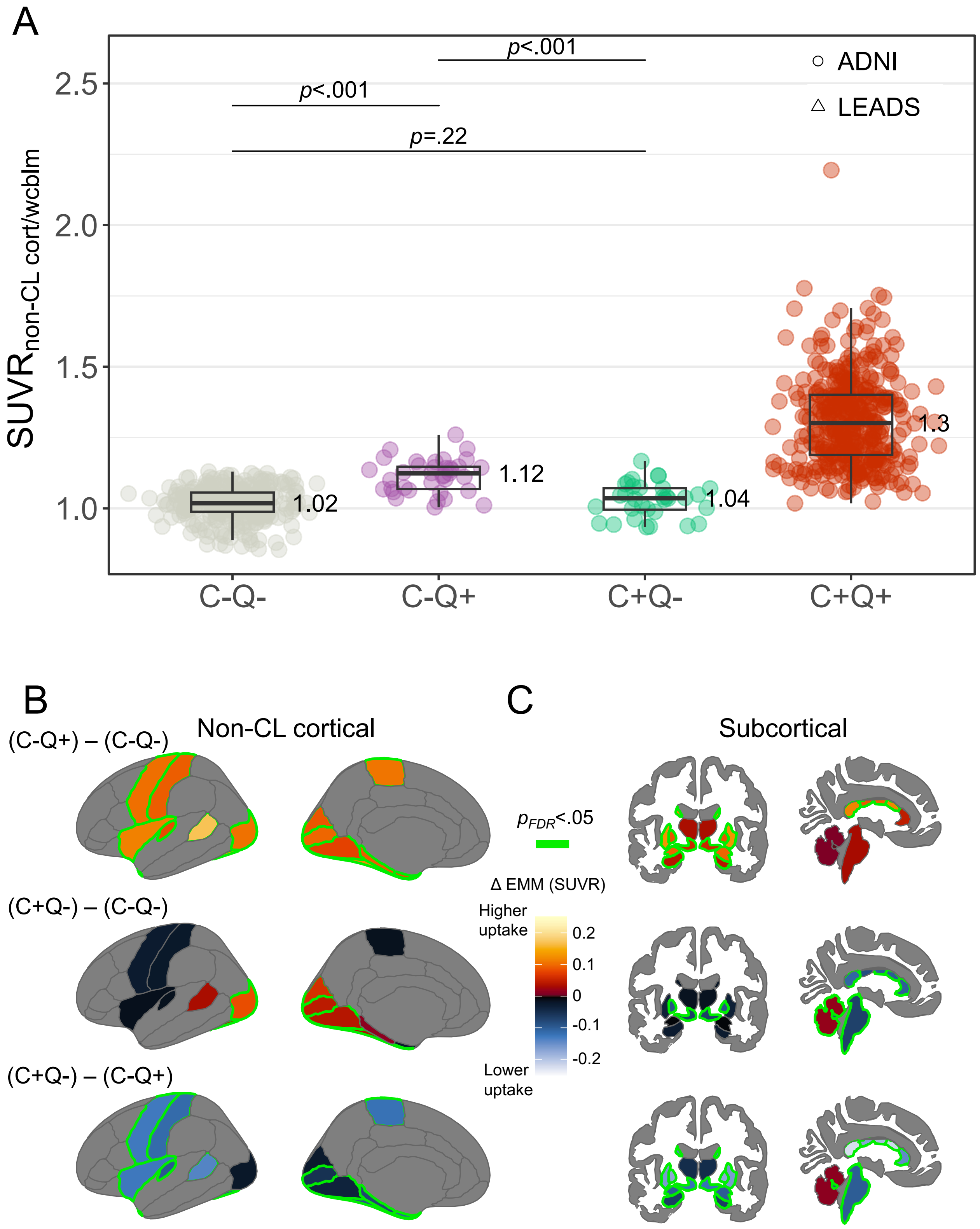


**Figure S5. Florbetapir uptake in the non-centiloid neocortex and subcortical regions.**

(**A**) Scatter plots depict the distribution of florbetapir SUVRs for the mask comprising all cortical regions outside of the centiloid mask across C/Q groups. Concordant negative (C-Q-) scans are shown in gray, and concordant positive (C+Q+) scans are in red. Discordant scans are in purple (C-Q+) and green (C+Q-). ADNI and LEADS participants are depicted with circles and triangles, respectively. Median SUVRs are displayed to the right of each group’s distribution. Significance of SUVR ΔEMM across C-Q- and the discordant groups is denoted by *p*-values. Cortical maps show SUVR ΔEMM across C/Q groups. ΔEMM are calculated for (**B**) bilateral cortical regions outside the centiloid mask and (**C**) subcortical regions. Subcortical regions include the amygdala, brainstem, caudate nucleus, corpus callosum subdivisions, cerebellar cortex and white matter, hippocampus, pallidum, putamen, thalamus proper, and ventral diencephalon. ΔEMM are expressed as the difference between group 1 and 2 (i.e., 1 - 2). Warmer colors indicate that the regional SUVR is larger in group 1 than in group 2, and cooler colors indicate that the regional SUVR is smaller in group 1 than in group 2. Regions with significant group differences in tracer uptake ($p<.05$ Benjamini-Hochberg adjusted across 90 tests=30 regions x 3 pairwise tests per model) are outlined in green. Abbreviations: ADNI, Alzheimer’s Disease Neuroimaging Initiative; C, clinical read binary status (positive or negative); ΔEMM, estimated marginal mean difference; LEADS, Longitudinal Early-onset Alzheimer’s Disease Study; non-CL cort, cortical regions outside the centiloid mask; Q, quantitative binary status (positive or negative); SUVR, standardized uptake value ratio; wcblm; whole cerebellum.

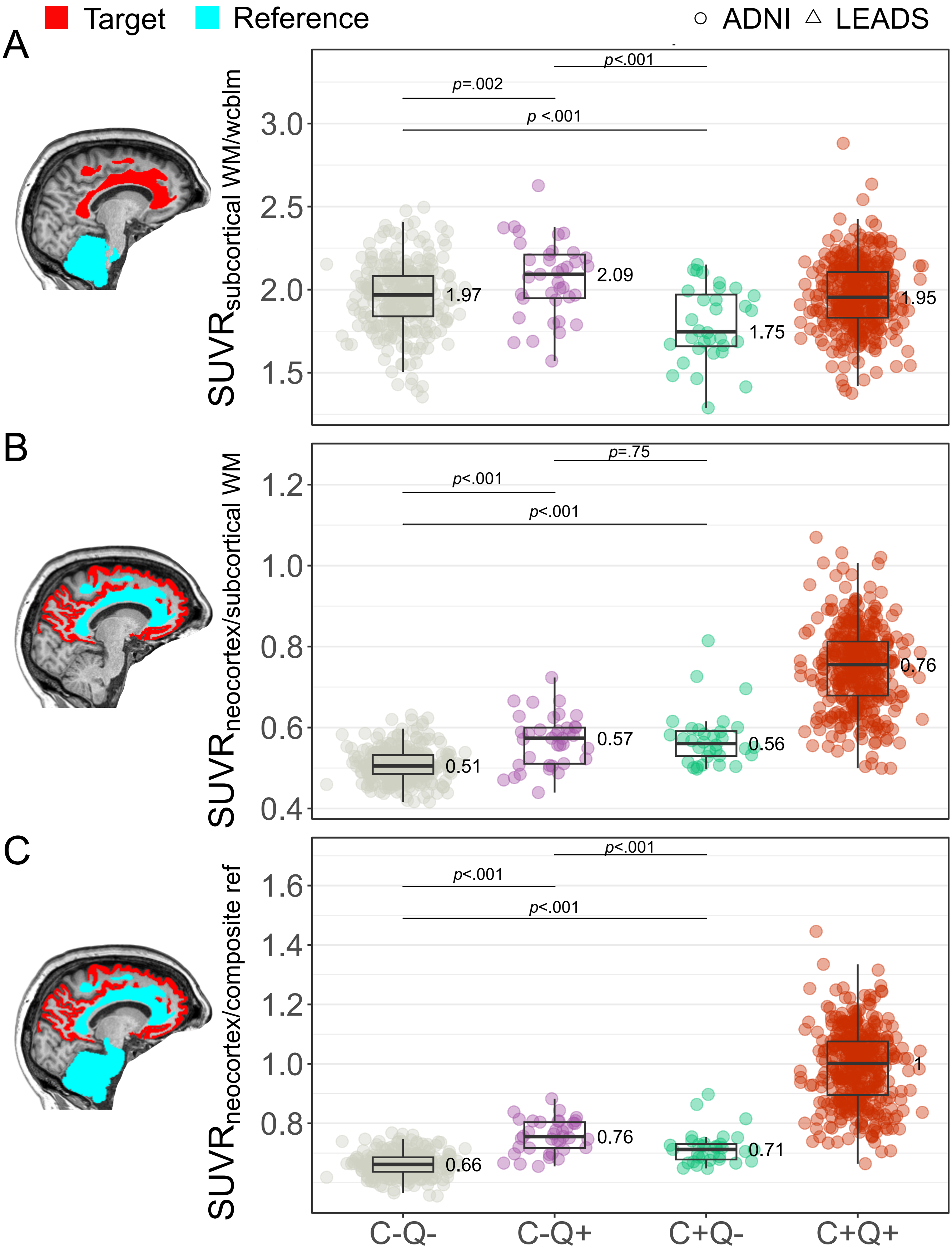



**Figure S6. Neocortical florbetapir PET signal renormalized by white matter tracer uptake.**

Scatter plots depict the distribution of florbetapir SUVRs in the (**A**) eroded subcortical white matter, (**B**) neocortex divided by the white matter reference region, and (**C**) neocortex divided by a composite reference region containing the eroded subcortical WM, whole cerebellum, and brainstem. Concordant negative (C-Q-) scans are shown in gray, and concordant positive (C+Q+) scans are in red. Discordant scans are in purple (C-Q+) and green (C+Q-). ADNI and LEADS participants are depicted with circles and triangles, respectively. Median SUVRs are displayed to the right of each group’s distribution. Significance of SUVR ΔEMM across C-Q- and discordant C/Q groups are denoted by *p*-values. Abbreviations: ADNI, Alzheimer’s Disease Neuroimaging Initiative; C, clinical read binary status (positive or negative); ΔEMM, estimated marginal mean difference; LEADS, Longitudinal Early-onset Alzheimer’s Disease Study; PET, positron emission tomography; Q, quantitative binary status (positive or negative); SUVR, standardized uptake value ratio; subcortical WM, subcortical white matter; wcblm, whole cerebellum.

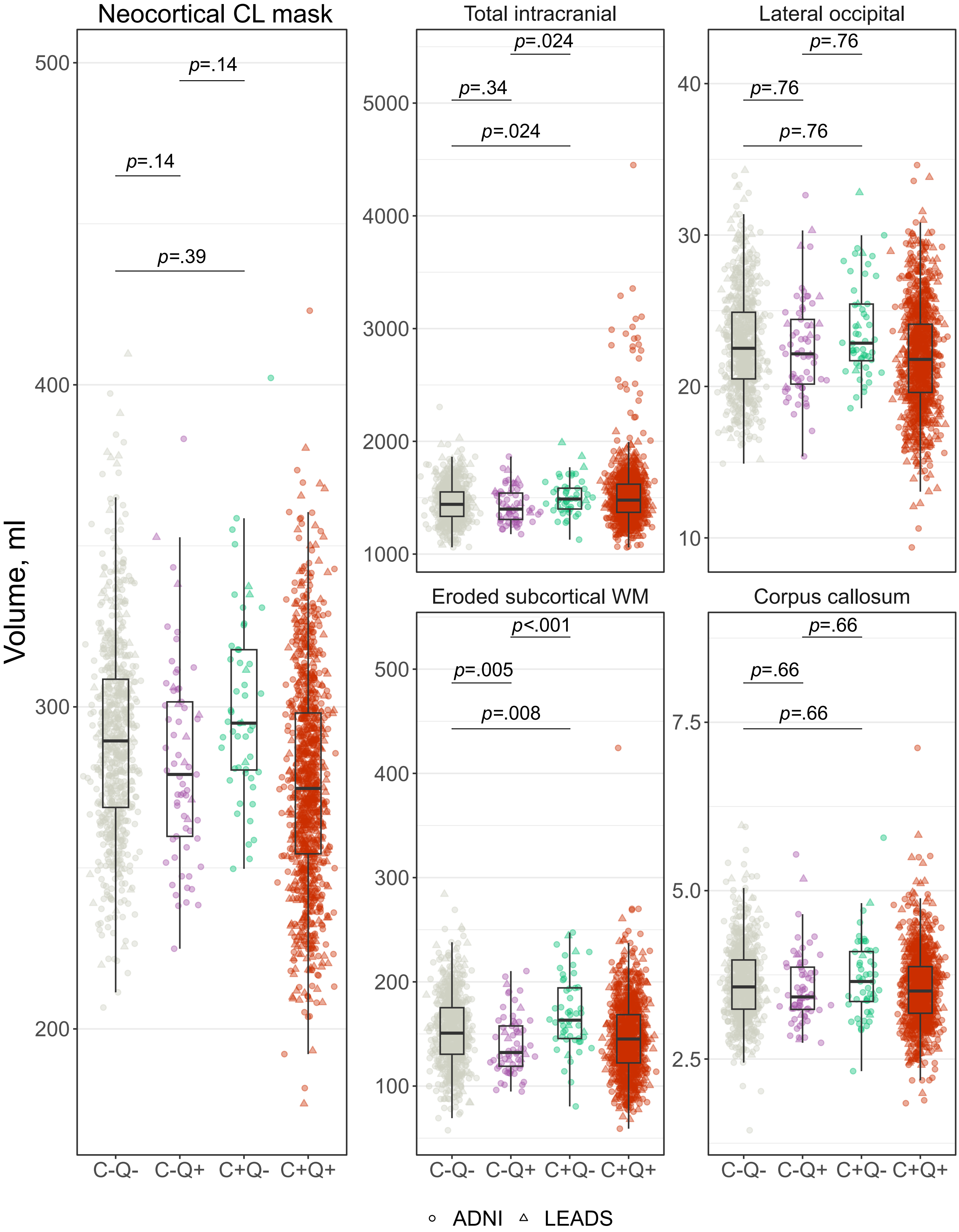


**Figure S7. Volume comparisons across C/Q groups.**

Scatter plots depict the distribution of volume in the neocortical mask, total intracranial space, occipital cortex, white matter, and corpus callosum. Concordant negative (C-Q-) scans are shown in gray, and concordant positive (C+Q+) scans are in red. Discordant scans are in purple (C-Q+) and green (C+Q-). ADNI and LEADS participants are depicted with circles and triangles, respectively. Median volumes are displayed to the right of each group’s distribution. Significance of volume ΔEMM across C-Q- and discordant C/Q groups are denoted by *p*-values.
Abbreviations: ADNI, Alzheimer’s Disease Neuroimaging Initiative; C, clinical read binary status (positive or negative); CL, centiloid; ΔEMM, estimated marginal mean difference; LEADS, Longitudinal Early-onset Alzheimer’s Disease Study; WM, white matter.

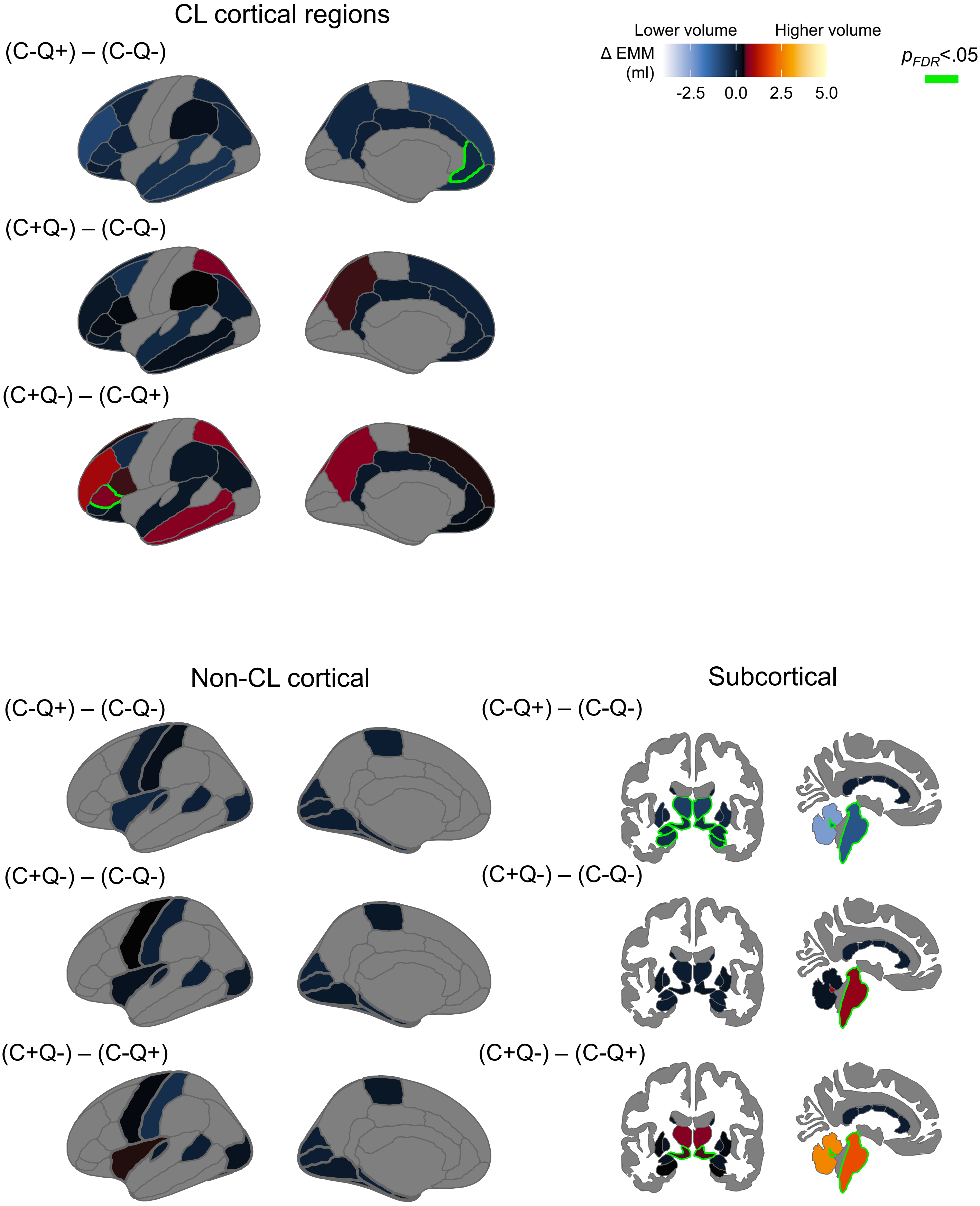



**Figure S8. Regional volume comparisons across C/Q groups.**

ΔEMM between C-Q- and the discordant groups. ΔEMM are expressed as the difference between group 1 and 2 (i.e., 1 - 2). Warmer colors indicate that the regional volume is larger in group 1 than in group 2, and cooler colors indicate that the regional volume is smaller in group 1 than in group 2. Regions with significant group differences in volume ($p$<.05 Benjamini-Hochberg adjusted across 60 CL cortical tests=20 CL cortical regions x 3 pairwise tests per model, or across 90 non-CL cortical and subcortical tests=30 non-CL cortical and subcortical regions x 3 pairwise tests per model) are outlined in green. Abbreviations: C, clinical read binary status (positive or negative); CL, centiloid; ΔEMM, estimated marginal mean difference.

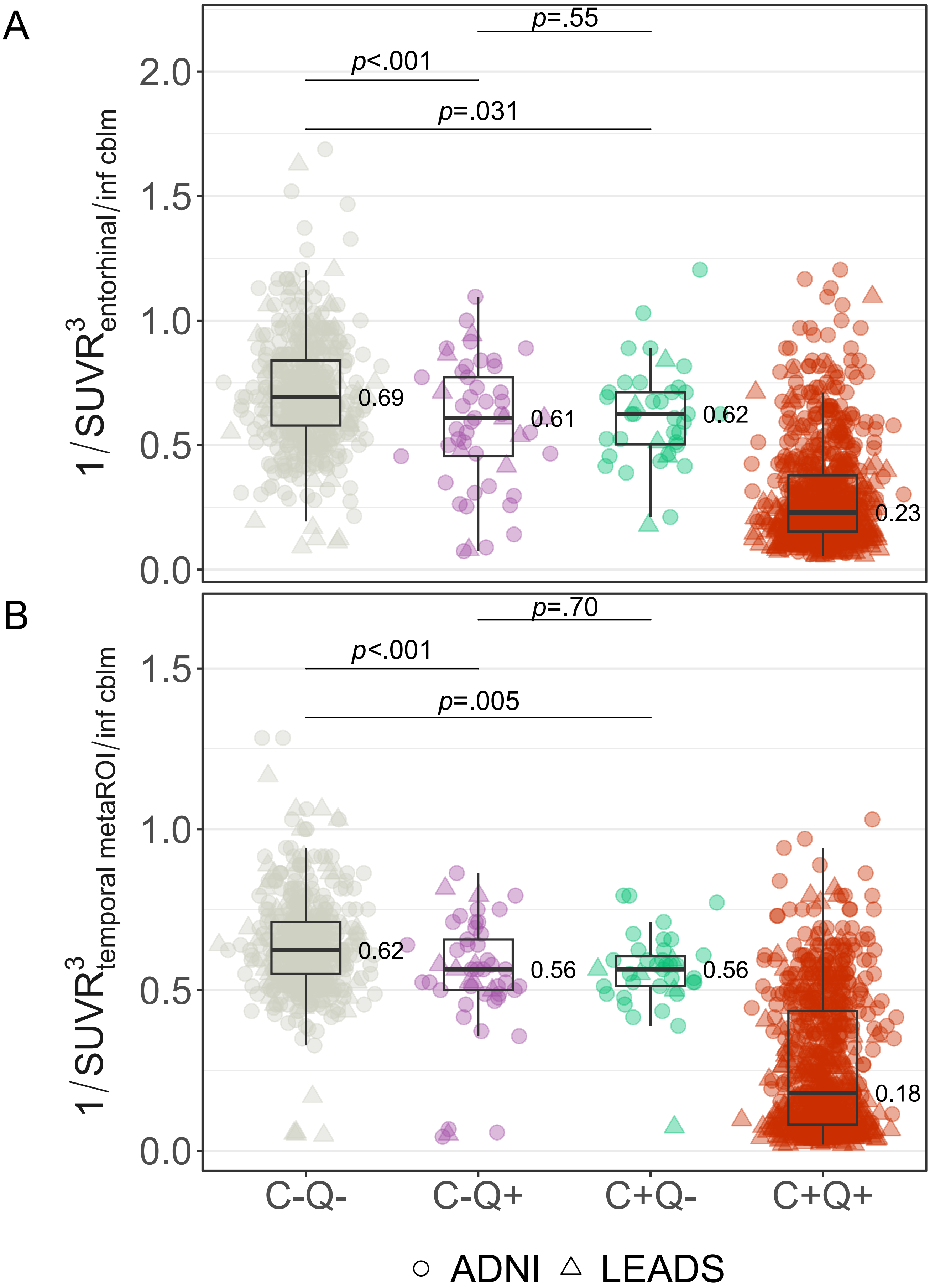


**Figure S9. Tau PET signal across C/Q groups.**

Scatter plots depict the distribution of flortaucipir SUVRs for the (**A**) entorhinal cortex and the (**B**) temporal metaROI. Concordant negative (C-Q-) scans are shown in gray, and concordant positive (C+Q+) scans are in red. Discordant scans are in purple (C-Q+) and green (C+Q-). ADNI and LEADS participants are depicted with circles and triangles, respectively. Median SUVRs are displayed to the right of each group’s distribution. Significance of SUVR ΔEMM across C-Q- and the discordant groups is denoted by *p*-values. SUVR is $1/x^3$ transformed, corresponding to the transformation used to facilitate model fit. Abbreviations: ADNI, Alzheimer’s Disease Neuroimaging Initiative; C, clinical read binary status (positive or negative); ΔEMM, estimated marginal mean difference; inf cblm, inferior cerebellar gray matter; LEADS, Longitudinal Early-onset Alzheimer’s Disease Study; Q, quantitative binary status (positive or negative); ROI, region of interest; SUVR, standardized uptake value ratio.

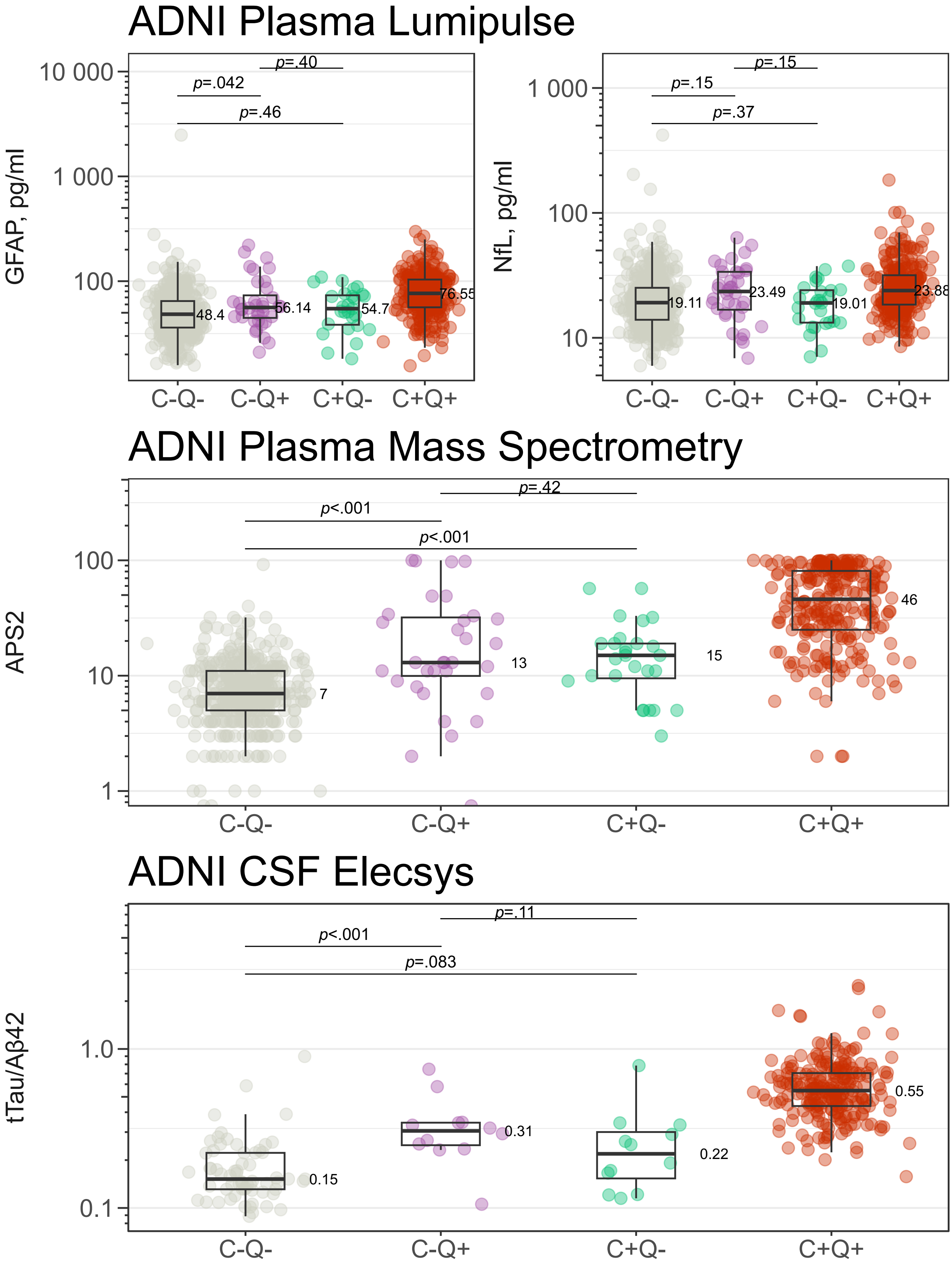


**Figure S10. Plasma characterization across C/Q groups.**

Scatter plots depict distributions of plasma levels of GFAP and NfL measured with the Fujirebio Lumipulse platform (top), APS2 calculated with plasma ratios of Aβ42/Aβ40 and ptau217/non-ptau217 measured with the $C_2N$ Diagnostics mass spectrometry platform (middle), and CSF ratio of tTau/Aβ42 measured with the Roche Elecsys platform (bottom). Concordant negative (C-Q-) scans are shown in gray, and concordant positive (C+Q+) scans are in red. Discordant scans are in purple (C-Q+) and green (C+Q-). ADNI and LEADS participants are depicted with circles and triangles, respectively. Median levels are displayed to the right of each group’s distribution. Significance of biomarker ΔEMM across C-Q- and the discordant groups is denoted by *p*-values. Abbreviations: Aβ, amyloid-beta; ADNI, Alzheimer’s Disease Neuroimaging Initiative; APS2, Amyloid Probability Score 2; C, clinical read binary status (positive or negative); CSF, cerebrospinal fluid; ΔEMM, estimated marginal mean difference; GFAP, glial fibrillary acidic protein; NfL, neurofilament light chain; ptau, phosphorylated tau; Q, quantitative binary status (positive or negative); tTau, total tau.

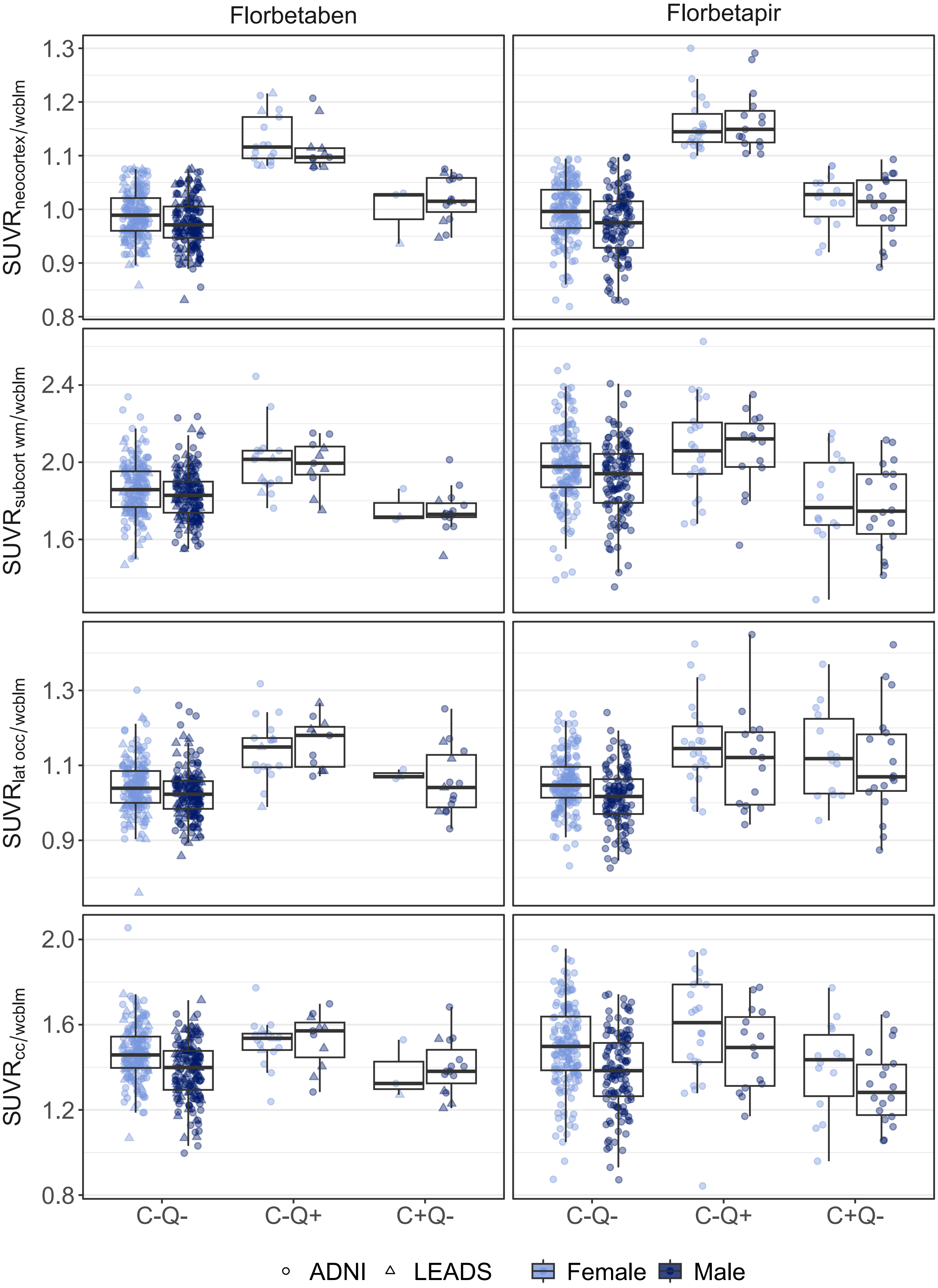


**Figure S11. Sex-by-C/Q interaction effects on regional amyloid tracer uptake.**

Scatter plots depict distributions of florbetaben (left) and florbetapir (right) SUVRs across C/Q groups, plotted by sex. Female participants are shown in light blue and male participants are in dark blue. ADNI and LEADS participants are depicted with circles and triangles, respectively. Abbreviations: ADNI, Alzheimer’s Disease Neuroimaging Initiative; C, clinical read binary status (positive or negative); cc, corpus callosum; lat occ, lateral occipital cortex; LEADS, Longitudinal Early-onset Alzheimer’s Disease Study; Q, quantitative binary status (positive or negative); subcort WM, subcortical white matter; SUVR, standardized uptake value ratio; wcblm; whole cerebellum
